# Dose-response associations of daily physical activity duration by intensity with cardiometabolic health: UK Biobank and NHANES

**DOI:** 10.64898/2026.11.29.26369241

**Authors:** Chenna Wang, Raaj K. Biswas, Nicholas A. Koemel, Matthew N. Ahmadi

## Abstract

**Background:** Physical activity (PA) is a modifiable lifestyle factor with established links to Cardiometabolic diseases (CMD), yet uncertainty remains regarding the optimal dose and intensity of PA, particularly across different population contexts. Advances in wearable accelerometry allow objective assessment of PA and facilitate more precise investigation of dose-response associations. Comparative analyses across cohorts provide an opportunity to evaluate the consistency of PA-CMD associations across various populations.

**Methods:** We analysed adults aged 20 years and older from National Health and Nutrition Examination Survey (NHANES) 2011–2014 and UK Biobank (UKBB). Participants wore wrist-worn accelerometers for seven days, and daily minutes of light (LPA), moderate (MPA), and vigorous PA (VPA) were derived using a harmonised machine-learning classification approach. Outcomes included a composite cardiometabolic z-score (based on BMI, waist circumference, triglycerides, HDL, LDL, HbA1c, and blood pressure) and individual biomarkers. PA-CMD associations were modelled using restricted cubic splines with adjustment for demographic, lifestyle, and clinical covariates. Primary analyses incorporated cohort-appropriate weighting, with additional unweighted sensitivity analyses conducted.

**Results:** In both cohorts, higher PA was associated with more favourable composite cardiometabolic profiles, with the strongest associations observed for VPA. Each additional minute of VPA was associated with an estimated difference in composite z-score of approximately −0.027 in UKBB and −0.017 in NHANES, with smaller associations for MPA and LPA. Across individual markers, higher PA, particularly VPA, was consistently associated with lower BMI and waist circumference and higher HDL in both cohorts, with generally steeper gradients in NHANES. Patterns were broadly consistent across multiple sensitivity analyses.

**Conclusions:** Higher accelerometer-measured PA, particularly VPA, was consistently associated with more favourable CMD profiles across UKBB and NHANES. The stronger PA-CMD associations observed in NHANES suggest that the magnitude of associations varies by population context. These findings support the robustness of PA-CMD associations across cohorts and highlight the importance of population context when interpreting dose-response patterns.

## INTRODUCTION

CMD, including cardiovascular disease (CVD), type 2 diabetes, and obesity, are leading contributors to global morbidity and mortality. Collectively, CMDs are responsible for over 20 million deaths annually ^1–4^. PA is a modifiable lifestyle factor with strong evidence supporting its role in improving cardiometabolic health ^5–10^. The optimal dose and intensity of PA for CVD prevention remain uncertain, with ongoing research reflecting persistent evidence gaps, particularly regarding dose-response relationships in population-based cohorts ^11, 12^. Advances in wearable accelerometry have enabled objective, large-scale measurement of PA, offering more accurate assessments than standard self-reported methods, enhancing our ability to investigate associations with cardiometabolic outcomes ^13, 14^.

Comparing cohorts from different countries enriches epidemiological research by enhancing the robustness and generalizability of findings across various populations. This approach allows researchers to examine and interpret differences in cardiometabolic health outcomes across geographies, cultures, and population groups, thereby strengthening understanding of global CMD patterns and risk factors. Such comparisons help clarify whether observed associations between PA and CMD outcomes reflect universal patterns or arise from population-specific influences. This broader lens is especially valuable considering ongoing concerns about limited reproducibility in single-cohort studies, often referred to as the replication crisis in observational research ^15^. Multi-cohort analyses allow analytic replication across independent datasets, improving estimate precision and stress-testing the consistency of effects under different sources of bias and context ^16, 17^. The systemic approach of integrating evidence across cohorts also supports precision public health, defined as providing the right intervention to the right population at the right time. By using large-scale cohort comparisons, it is possible to identify population subgroups, exposures, and contexts in which PA-CMD associations differ, providing a basis for generating hypotheses about population-specific PA interventions to reduce CMD risk more effectively ^18^. By contrasting cohorts with markedly different demographic, socioeconomic, and risk profiles, we aim to (i) test the generalizability of PA-cardiometabolic associations and (ii) identify population groups in which specific PA intensities confer the greatest relative benefit.

Previous comparative studies of NHANES and UKBB have revealed distinct differences in baseline demographic and health profiles ^19–21^. NHANES employs a multi-year, stratified, clustered four-stage design to ensure a nationally representative sample of the non-institutionalised US population ^22^. In contrast, UKBB, with 5.5% participation rate from individuals aged 40-69 living near assessment centers, is not entirely representative of the UK general population. Compared to national benchmarks, UKBB participants are more likely to have higher socioeconomic status, engage in higher levels of PA, report lower rates of smoking, consume less alcohol, and exhibit generally better overall health ^23^. At age 70-74, UKBB participants had 46.2% lower all-cause mortality in men and 55.5% lower in women compared to age-matched individuals in the general UK population ^23^. This healthy volunteer bias primarily affects prevalence estimates of lifestyle risk factors and can also influence certain exposure-disease associations if uncorrected ^24^. Despite these limitations, UKBB’s large sample size and detailed exposure data enable robust exposure-disease analyses when appropriate adjustments are applied ^23^.

This study aimed to compare the dose-response associations between daily time spent in LPA, MPA, and VPA and cardiometabolic health profiles within each cohort, and to assess the consistency of these associations across the two cohorts, using valid wrist-worn accelerometry data.

## METHOD

### Study Design and Participants

We examined how the daily duration of LPA, MPA, and VPA was associated with composite cardiometabolic z-score as well as individual cardiometabolic biomarkers in UKBB and NHANES.

The study population comprises adults aged 20 years and older from NHANES ^22^ and UKBB^25^. Supplementary figure 1 illustrates the derivation of the analytic sample.

#### NHANES

Participants were selected during 2011–2014 through a multi-stage probability sampling design that reflects the noninstitutionalized U.S. population aged ≥20 years, with oversampling of racial/ethnic minorities, low-income individuals, and older adults ^22^. During this period, participants were invited to wear accelerometers (ActiGraph model GT3X+, Pensacola, FL) on their non-dominant wrist to objectively measure PA over seven consecutive days ^22^.

#### UKBB

Participants were enrolled between 2006 to 2010, comprising a prospective, population-based cohort of 500,000 individuals aged 40-69 years at recruitment, although not nationally representative of UK population ^26, 27^. From June 2013 to December 2015, a subsample of 103,684 participants wore an Axivity AX3 accelerometer (Axivity, Newcastle, UK) on their dominant wrist continuously for a week ^13^. These devices recorded triaxial accelerations, thus allowing detailed activity profiles to be established ^13, 22^.

Participants from both cohorts were excluded if they had fewer than three valid monitoring days, which must include at least one weekend day with sufficient wear time ^28–34^. We also excluded those with incorrect usage, such as not wearing the monitor to sleep on each valid wear day or wearing it on the incorrect wrist ^28, 31, 32^. In NHANES, missing covariates were addressed through imputation, whereas in UKBB, such cases were excluded.

### Wearable device-based PA assessment and classification

Accelerometry data from both cohorts were processed using identical algorithms and thresholds. PA intensities were accurately classified using a machine-learning-based system, specifically employing a Random Forest (RF) classifier. The classification process involved a two-stage RF activity classifier that has been validated in previous research ^28, 31–37^. The algorithm segments activity into 10-second windows and categorizes movements into sedentary, standing utilitarian, walking, and vigorous/high-energy activities, which are subsequently mapped to sedentary, light, moderate, or vigorous intensities. Specific acceleration values determined the intensity: light activities registered less than 100 mg, moderate activities began at 100 mg, and vigorous activities were recognized at accelerations exceeding 400 mg ^31–33, 38^. We then aggregated the time spent in each activity intensity band over all valid wear days for comprehensive PA volume calculations. This classification scheme has been validated against direct observation in independent samples from the US ^39^ and Australia ^40^, demonstrating high validity with 84.6% overall accuracy ^31^.

### Assessment of cardiometabolic health markers

Body measurement data were collected by trained health technicians utilizing standardized and regularly calibrated equipment within the Mobile Examination Centers of NHANES and at UKBB Assessment Centre ^22, 25^. Participants provided blood samples for the analysis of cardiometabolic health biomarkers, including high-density lipoprotein cholesterol (HDL), low-density lipoprotein cholesterol (LDL), triglycerides, and hemoglobin A1c (HbA1c). The protocols for blood biomarker assessment and the harmonization process across cohorts are detailed in the Supplementary Table 1.

We adopted a previously validated method to derive a composite cardiometabolic health score in each cohort based on seven individual markers: body mass index (BMI), waist circumference, triglycerides, HDL, LDL, HbA1c, and blood pressure (BP) ^5, 41^. A composite cardiometabolic health score was calculated as the mean of individual standardized scores, with HDL values inverted so that higher scores uniformly reflected poorer cardiometabolic health, given that elevated HDL is protective against CVD ^5, 42^.

### Statistical analysis

The durations for LPA, MPA, VPA, and the values for BMI, waist circumferences, HbA1c, HDL, LDL, triglyceride, systolic blood pressure (SBP), and diastolic blood pressure (DBP) were truncated at the 2.5th and 97.5th percentiles to reduce the potential influence of sparse data ^28, 31, 33, 34, 36^. We used restricted cubic splines to assess the dose-response relationships between the daily durations of different intensities of PA and composite cardiometabolic health z-scores and individual biomarkers. Knots for the splines were placed at the 10th, 50th, and 90th percentiles of the PA distributions ^31–34^. The reference data point for all main models corresponded to the minimum data point within each intensity band: 0 minutes per day for VPA, 4 minutes per day for MPA, and 38 minutes per day for LPA. We adjusted for potential confounders, including age, sex, education level, smoking status, alcohol consumption, fruit and vegetable intake, previous CVD, family history of CVD, sleep duration, medication usage, and ethnicity. All covariates were harmonized across UKBB and NHANES, as detailed in Supplementary Table 2.

Primary analysis incorporated appropriate weighting approaches for each cohort ^24, 43, 44^. In NHANES, we applied surveys to account for the complex, multistage sampling design ^22^. In UKBB, we used inverse probability weighting (IPW) to mitigate the healthy volunteer bias ^45^. To account for the confounding influence of other PA intensities, we adjusted for energy expenditure from other intensity domains in all models, except for MPA in NHANES ^28, 30, 32, 36, 37^. Because MPA in NHANES correlated highly with energy expenditure from other PA intensities (Pearson’s r = 0.56; VIF > 40), we used the residual method to adjust for collinearity ^46^. All analyses were performed using R (version 4.4.0).

## RESULTS

### Cohort characteristics

Descriptions of the demographic characteristics and individual cardiometabolic markers by cohort are provided in Supplementary Table 3. UKBB includes approximately 90% participants aged 40-69 years, while NHANES spans a broader age range with around 35% aged 20-39 and 11% aged 70 or older. Although sex distribution is similar across cohorts, UKBB is 94.7% White, whereas NHANES includes greater ethnic diversity, with 67.3% White, 10.5% Black, 5.1% Asian, and 17.1% other ethnicities. NHANES has a higher prevalence of current smoking (18.8% vs. 8.4% in UKBB) but lower rates of alcohol consumption above guidelines (20.9% vs. 36.5%). NHANES participants showed more favourable LDL (114.6 vs. 136.1 mg/dL) and BP profiles (mean SBP/DBP 121.3/70.9 mm Hg vs. 136.0/81.3 mm Hg) but had a higher mean HbA1c (5.60% vs. 5.33%) and BMI (28.7 vs. 26.6 kg/m. UKBB participants exhibited more favourable HDL levels (56.3 vs. 52.8 mg/dL) and lower mean waist circumference (88.1 vs. 98.9 cm).

Table 1 presents participants’ daily durations of LPA, MPA, and VPA by cardiometabolic biomarkers, while Supplementary Table 4 shows PA durations stratified by demographic characteristics. There is a markedly higher engagement in various intensities of physical activities among UKBB participants relative to those in NHANES. For example, mean MPA duration was 33.16 minutes per day in UKBB compared with 19.32 minutes per day in NHANES, and VPA averaged 6.75 versus 2.98 minutes per day, respectively. This higher exposure to PA provides an important backdrop for interpreting subsequent between-cohort differences in cardiometabolic profiles.

**Table 1.** Average daily duration of light, moderate, and vigorous physical activity by cardiometabolic biomarker categories in UK Biobank and NHANES.

|  | *UKBB LPA daily duration, mean (SD)* | *UKBB MPA daily duration, mean (SD)* | *UKBB VPA daily duration, mean (SD)* | *NHANES LPA daily duration, mean (SD)* | *NHANES MPA daily duration, mean (SD)* | *NHANES VPA daily duration, mean (SD)* |
|---|---|---|---|---|---|---|
| *Overall* | 113.22 (57.20) | 33.16 (22.11) | 6.75 (6.77) | 68.62 (21.09) | 19.32 (15.09) | 2.98 (3.82) |
| *Cardiometabolic composite z-score* |  |  |  |  |  |  |
| *Q1* | 115.97 (58.90) | 36.20 (22.61) | 7.57 (6.91) | 73.85 (21.24) | 19.73 (14.43) | 3.97 (4.49) |
| *Q2* | 114.83 (57.91) | 34.03 (22.05) | 6.92 (6.79) | 69.91 (19.58) | 20.97 (14.95) | 3.28 (4.02) |
| *Q3* | 112.95 (56.04) | 32.32 (21.30) | 6.66 (6.81) | 67.42 (20.68) | 19.28 (15.01) | 2.68 (3.61) |
| *Q4* | 109.55 (55.31) | 29.52 (21.54) | 5.71 (6.39) | 64.45 (21.93) | 17.86 (15.00) | 1.94 (2.60) |
| *BMI* |  |  |  |  |  |  |
| *Normal weight* | 116.49 (58.54) | 35.96 (22.49) | 7.66 (7.06) | 74.46 (21.14) | 20.21 (15.10) | 3.69 (4.35) |
| *Pre-obesity* | 112.34 (56.61) | 32.79 (21.76) | 6.67 (6.65) | 68.27 (20.49) | 20.15 (15.35) | 3.20 (3.93) |
| *Obesity class I* | 108.74 (55.17) | 29.35 (21.48) | 5.46 (6.24) | 66.71 (20.75) | 19.23 (15.58) | 2.55 (3.36) |
| *Obesity class II* | 107.67 (55.04) | 25.37 (19.78) | 4.09 (5.37) | 62.53 (18.98) | 16.66 (13.41) | 1.93 (2.64) |
| *Obesity class III* |  |  |  | 57.87 (20.39) | 14.28 (12.36) | 1.41 (2.01) |
| *Waist circumference* |  |  |  |  |  |  |
| *Normal* | 116.30 (58.55) | 35.89 (22.37) | 7.86 (7.10) | 73.38 (21.20) | 24.58 (15.86) | 4.62 (4.74) |
| *Increased Metabolic Complication* | 112.60 (56.52) | 32.87 (21.84) | 6.48 (6.58) | 72.06 (21.16) | 21.87 (15.67) | 3.55 (4.08) |
| *Substantially Increased Metabolic Complication* | 108.26 (54.92) | 28.49 (21.06) | 5.00 (5.89) | 65.78 (20.42) | 16.62 (13.82) | 2.18 (3.02) |
| *BP* |  |  |  |  |  |  |
| *Normal* | 113.87 (58.02) | 34.71 (21.94) | 7.22 (6.86) | 69.46 (20.62) | 20.18 (14.90) | 3.58 (4.16) |
| *Elevated* | 114.05 (57.66) | 34.91 (22.68) | 7.22 (6.85) | 68.26 (21.00) | 19.56 (14.93) | 2.72 (3.50) |
| *Hypertension Stage 1* | 113.34 (56.96) | 32.88 (22.10) | 6.70 (6.77) | 68.01 (21.52) | 19.29 (15.09) | 2.54 (3.50) |
| *Hypertension Stage 2* | 112.18 (56.51) | 31.49 (21.72) | 6.28 (6.64) | 65.52 (21.17) | 14.67 (14.52) | 1.68 (2.82) |
| *HbA1c* |  |  |  |  |  |  |
| *Normal* | 113.77 (57.27) | 33.77 (22.14) | 6.95 (6.79) | 70.05 (20.83) | 21.12 (15.06) | 3.47 (4.07) |
| *Prediabetes* | 109.90 (56.71) | 29.24 (21.44) | 5.46 (6.44) | 67.15 (21.10) | 16.78 (15.05) | 2.15 (3.12) |
| *Diabetes* |  |  |  | 61.67 (21.43) | 11.61 (11.43) | 1.28 (2.21) |
| *HDL* |  |  |  |  |  |  |
| *Within guideline* | 114.44 (57.50) | 33.90 (22.21) | 7.02 (6.87) | 70.05 (21.14) | 20.08 (15.35) | 3.31 (4.12) |
| *Lower than guideline* | 108.85 (55.87) | 30.04 (21.32) | 5.67 (6.24) | 65.93 (20.62) | 18.02 (14.40) | 2.39 (3.08) |
| *LDL* |  |  |  |  |  |  |
| *Optimal* | 113.10 (58.18) | 32.04 (22.13) | 6.65 (6.81) | 68.01 (21.61) | 18.25 (14.80) | 2.97 (3.93) |
| *Near optimal/above optimal* | 113.76 (57.31) | 33.82 (22.26) | 6.95 (6.76) | 69.56 (20.92) | 20.08 (14.85) | 3.12 (3.93) |
| *Borderline high* | 113.50 (57.15) | 33.51 (21.99) | 6.81 (6.78) | 69.74 (21.60) | 20.19 (15.04) | 2.84 (3.68) |
| *High* | 112.90 (57.08) | 32.51 (22.15) | 6.63 (6.78) | 69.31 (20.61) | 19.79 (15.68) | 2.63 (3.16) |
| *Very high* | 111.75 (57.08) | 32.39 (22.07) | 6.02 (6.41) |  |  |  |
| *Triglyceride* |  |  |  |  |  |  |
| *Normal* | 114.65 (58.00) | 34.21 (22.35) | 7.02 (6.82) | 70.06 (21.27) | 19.76 (14.93) | 3.08 (3.92) |
| *Borderline high* | 110.76 (56.53) | 31.05 (21.18) | 6.33 (6.70) | 66.71 (21.06) | 18.81 (15.24) | 2.64 (3.61) |
| *High* | 110.90 (55.56) | 31.64 (21.97) | 6.24 (6.58) | 63.83 (20.92) | 17.89 (15.13) | 2.42 (3.10) |
| *Very high* | 113.01 (52.79) | 31.04 (21.56) | 6.34 (6.39) | 67.69 (22.97) | 26.87 (18.54) | 3.33 (3.65) |
| *Self-rated health* |  |  |  |  |  |  |
| *Excellent* | 115.74 (58.27) | 35.46 (22.22) | 7.74 (6.99) | 70.32 (20.41) | 20.50 (14.54) | 3.46 (4.11) |
| *Good* | 114.10 (57.31) | 33.73 (22.10) | 6.83 (6.75) | 67.64 (21.53) | 19.16 (15.41) | 2.77 (3.63) |
| *Fair* | 107.83 (55.11) | 28.54 (21.03) | 5.36 (6.37) | 66.40 (21.57) | 16.21 (15.43) | 2.16 (3.10) |
| *Poor* | 101.40 (53.14) | 25.30 (21.34) | 4.18 (5.73) | 61.16 (21.26) | 13.70 (14.67) | 1.32 (2.26) |

*PA variables (LPA, MPA, VPA), anthropometric measures (BMI, waist circumference), and cardiometabolic biomarkers (HbA1c, HDL, LDL, triglycerides, SBP and DBP) were truncated at the 2.5th and 97.5th percentiles.*
*Categories for HbA1c were defined according to the American Diabetes Association (ADA): normal (<5.7%), prediabetes (5.7-6.4%), and diabetes (≥6.5%).*
*Lipid biomarker thresholds followed the National Cholesterol Education Program Adult Treatment Panel III (NCEP ATP III) guidelines. HDL thresholds were sex-specific: within guideline if >40 mg/dL for men or >50 mg/dL for women. LDL categories were defined as optimal (<100 mg/dL), near optimal/above optimal (100-129 mg/dL), borderline high (130-159 mg/dL), high (160-189 mg/dL), and very high (≥190 mg/dL). Triglyceride categories were normal (<150 mg/dL), borderline high (150-199 mg/dL), high (200-499 mg/dL), and very high (≥500 mg/dL).*
*BMI and waist circumference classifications were based on World Health Organization (WHO) standards. BMI thresholds were underweight (<18.5 kg/m<sup>2</sup>), normal weight (18.5-24.9 kg/m<sup>2</sup>), pre-obesity (25.0-29.9 kg/m<sup>2</sup>), obesity class I (30.0-34.9 kg/m<sup>2</sup>), obesity class II (35.0-39.9 kg/m<sup>2</sup>), and obesity class III (≥40.0 kg/m<sup>2</sup>).*
*Waist circumference categories were defined separately by sex: for men, normal (<94 cm), increased metabolic complication risk (94-101.9 cm), and substantially increased risk (≥102 cm); for women, normal (<80 cm), increased risk (80-87.9 cm), and substantially increased risk (≥88 cm).*
*BP categories followed current American Heart Association guidelines: normal (SBP <120 mm Hg and DBP <80 mm Hg), elevated (SBP 120-129 mm Hg and DBP <80 mm Hg), hypertension stage 1 (SBP 130-139 mm Hg or DBP 80-89 mm Hg), and hypertension stage 2 (SBP ≥140 mm Hg or DBP ≥90 mm Hg).*
*Data are weighted and harmonized between cohorts.*

### Composite cardiometabolic health score

Our analysis showed varying dose-response relationships between different intensities of PA (LPA, MPA, VPA) and the composite cardiometabolic health score (Figure 1). In both UKBB and NHANES, higher PA levels were associated with a more favourable cardiometabolic profile (i.e., lower z-score), with magnitudes differing by intensity. VPA demonstrated the strongest association: each additional minute was associated with an estimated difference in the composite z-score of approximately −0.027 in UKBB and −0.017 in NHANES. MPA followed, with per-minute difference of −0.003 and −0.009 in UKBB and NHANES, respectively. LPA showed the weakest associations in both cohorts.

**Figure 1:**
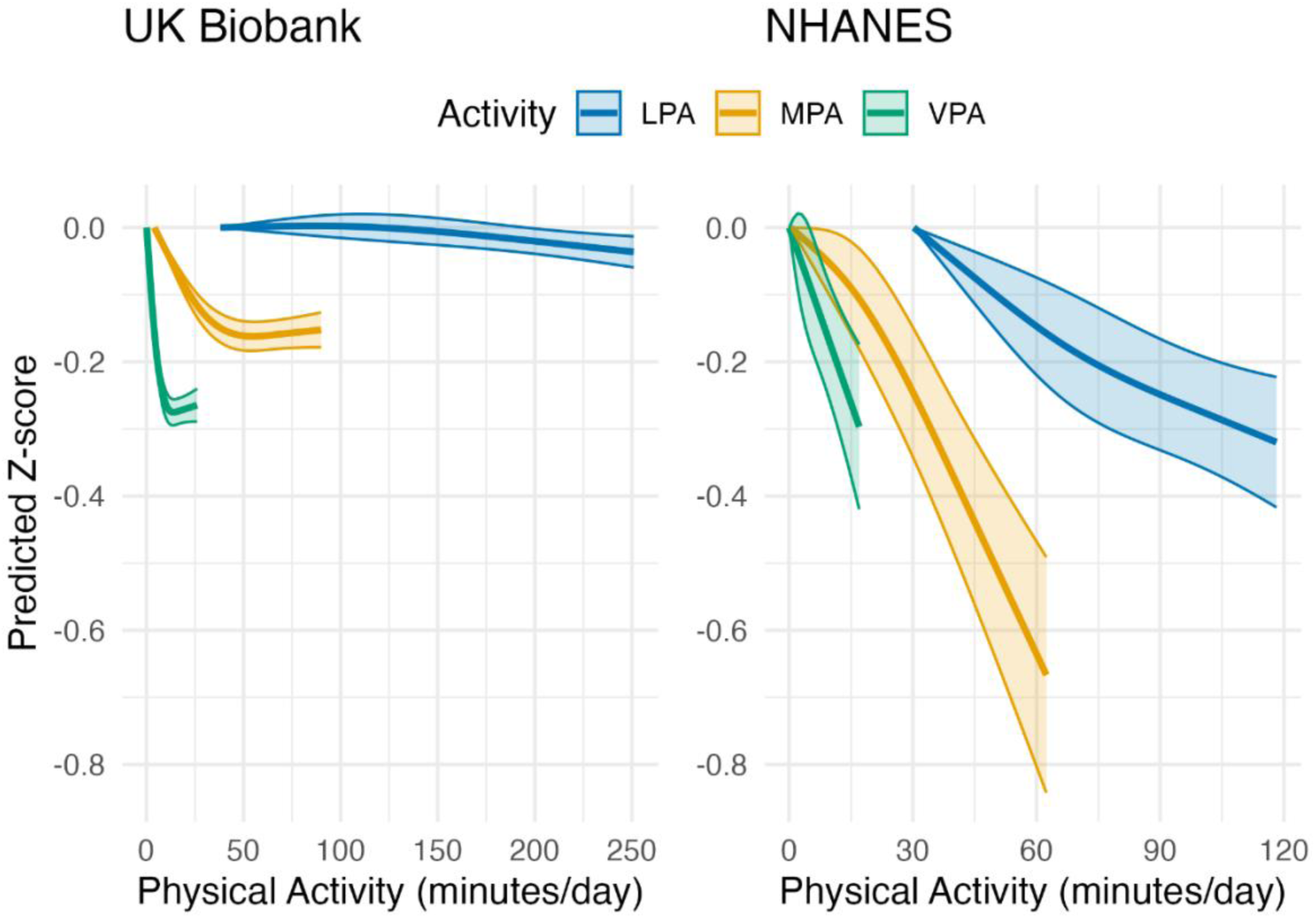
Associations of daily duration of light, moderate, and vigorous physical activity with composite cardiometabolic z-score in UK Biobank and NHANES. Models were estimated using restricted cubic splines with knots at the 10th, 50th, and 90th percentiles of each activity intensity distribution. Predicted z-scores are adjusted for age, sex, education level, smoking status, alcohol consumption, fruit and vegetable intake, previous CVD, family history of CVD, sleep duration, medication usage, and ethnicity. Shaded areas indicate 95% confidence intervals. Lower z-scores represent more favourable cardiometabolic health profiles.

### Individual cardiometabolic health markers

#### BMI and waist circumference

Across both UKBB and NHANES cohorts, greater durations of LPA, MPA, and VPA were inversely associated with BMI and waist circumference (Figure 2). The strength of association increased with activity intensity with VPA demonstrating the strongest associations in both cohorts. In NHANES, per-minute reductions in BMI and waist circumference were consistently larger than in UKBB. For example, each additional minute of VPA was associated with a BMI reduction of −0.33 kg/m² and a waist circumference reduction of −1.17 cm in NHANES, compared to −0.19 kg/m² and −0.51 cm, respectively, in UKBB.

**Figure 2:**
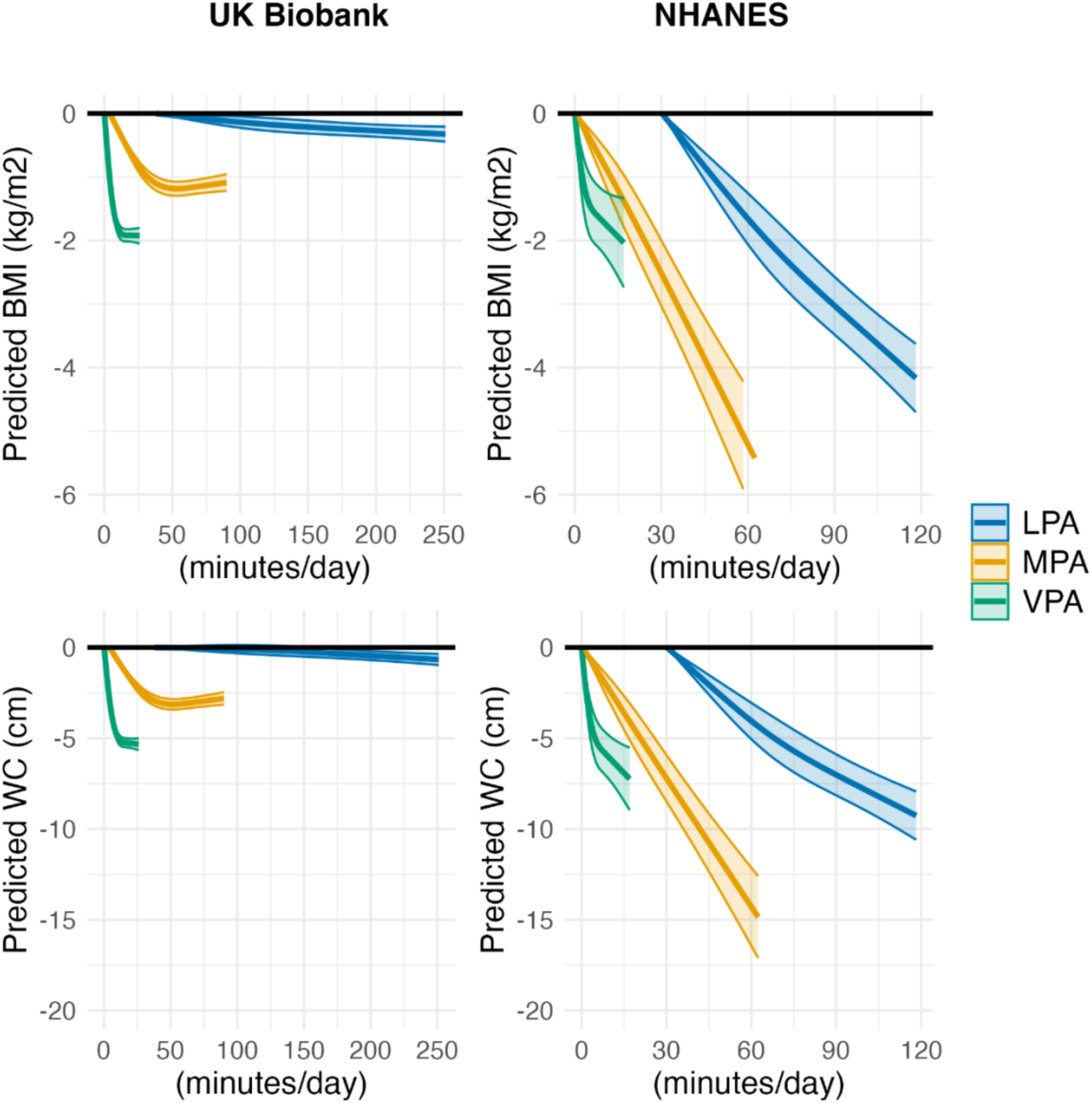
Associations of daily duration of light, moderate, and vigorous physical activity with adiposity markers (body mass index and waist circumference) in UK Biobank and NHANES. Models were estimated using restricted cubic splines with knots at the 10th, 50th, and 90th percentiles of each activity intensity distribution. Predicted z-scores are adjusted for age, sex, education level, smoking status, alcohol consumption, fruit and vegetable intake, previous CVD, family history of CVD, sleep duration, medication usage, and ethnicity. Shaded areas indicate 95% confidence intervals. Both BMI and waist circumference were truncated at the 2.5th and 97.5th percentiles to minimize influence from extreme values.

#### Lipid biomarkers

We found a consistent inverse association of higher-intensity PA, particularly VPA, on lipid biomarkers, with some cohort-specific differences For HDL, each minute of VPA was associated with an increase of 0.29 mg/dL in UKBB and 0.51 mg/dL in NHANES. MPA and LPA showed weaker inverse associations, with consistently larger estimated effects observed in NHANES (Figure 3).

**Figure 3:**
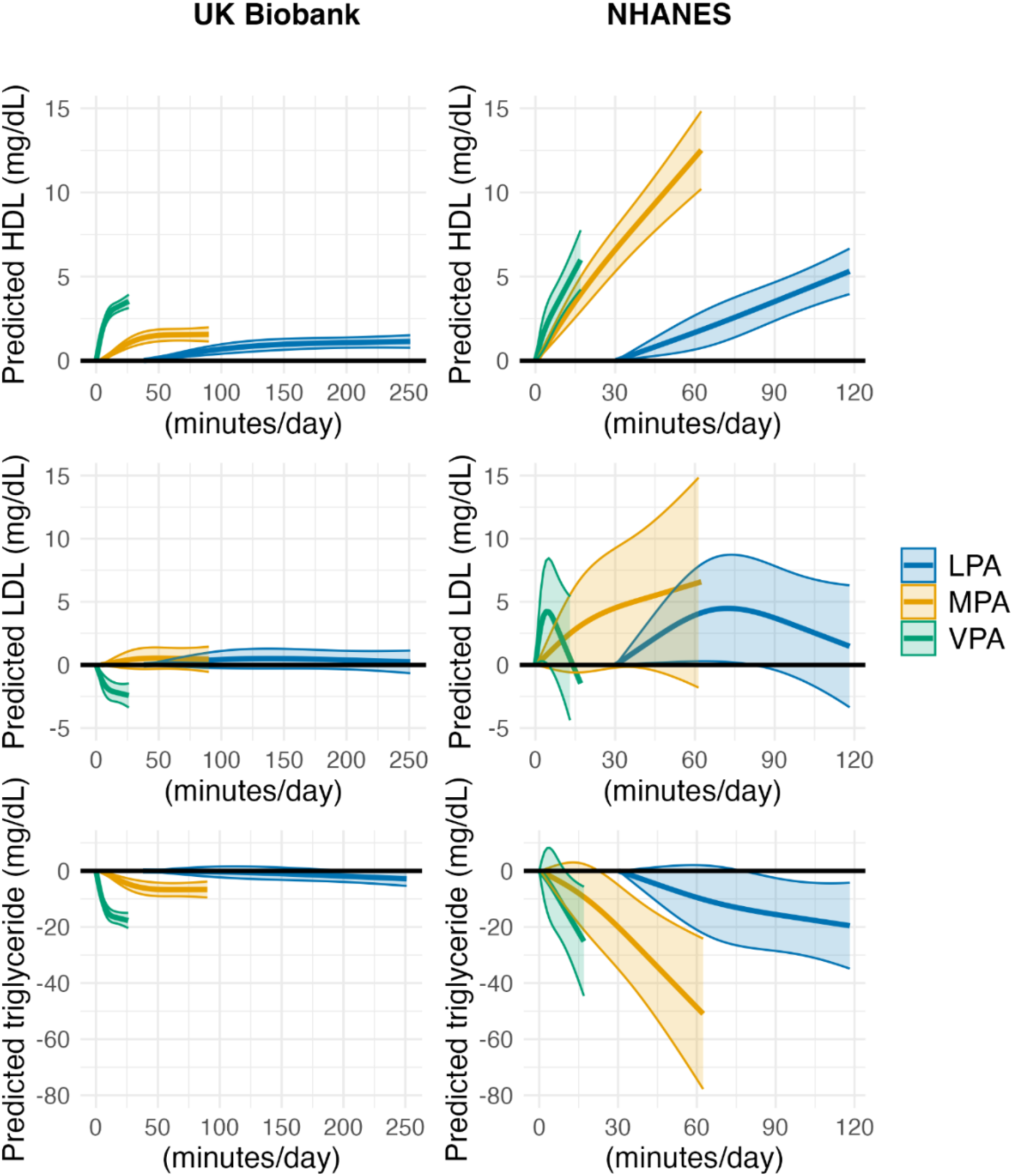
Associations of daily duration of light, moderate, and vigorous physical activity with lipid biomarkers (high-density lipoprotein cholesterol, low-density lipoprotein cholesterol, and triglycerides) in UK Biobank and NHANES. Models were estimated using restricted cubic splines with knots at the 10th, 50th, and 90th percentiles of each activity intensity distribution. Predicted z-scores are adjusted for age, sex, education level, smoking status, alcohol consumption, fruit and vegetable intake, previous CVD, family history of CVD, sleep duration, medication usage, and ethnicity. Shaded areas indicate 95% confidence intervals. Lipid biomarkers were harmonized across cohorts, and values were truncated at the 2.5th and 97.5th percentiles to reduce the influence of extreme observations.

For LDL, in UKBB, each minute of VPA was associated with approximately −0.20 mg/dL difference in LDL, whereas associations for LPA (p = 0.24) and MPA (p = 0.22) were not statistically significant. In contrast, in NHANES, each minute of MPA was associated with approximately +0.21 mg/dL difference in LDL level, while associations for LPA (p = 0.14) and VPA (p = 0.56) were not statistically significant (Figure 3).

In UKBB, MPA and VPA were significantly assocaited with reductions in triglycerides of 0.12 and 1.49 mg/dL per minute, respectively (Figure 3). In NHANES, significant reductions were observed for LPA and MPA, but not with VPA, possibly reflecting limited exposure duration (Figure 3).

#### HbA1c and BP

HbA1c was inversly associated with both VPA and MPA in both cohorts, while LPA showed a statistically significant association only in NHANES (Figure 4).

**Figure 4:**
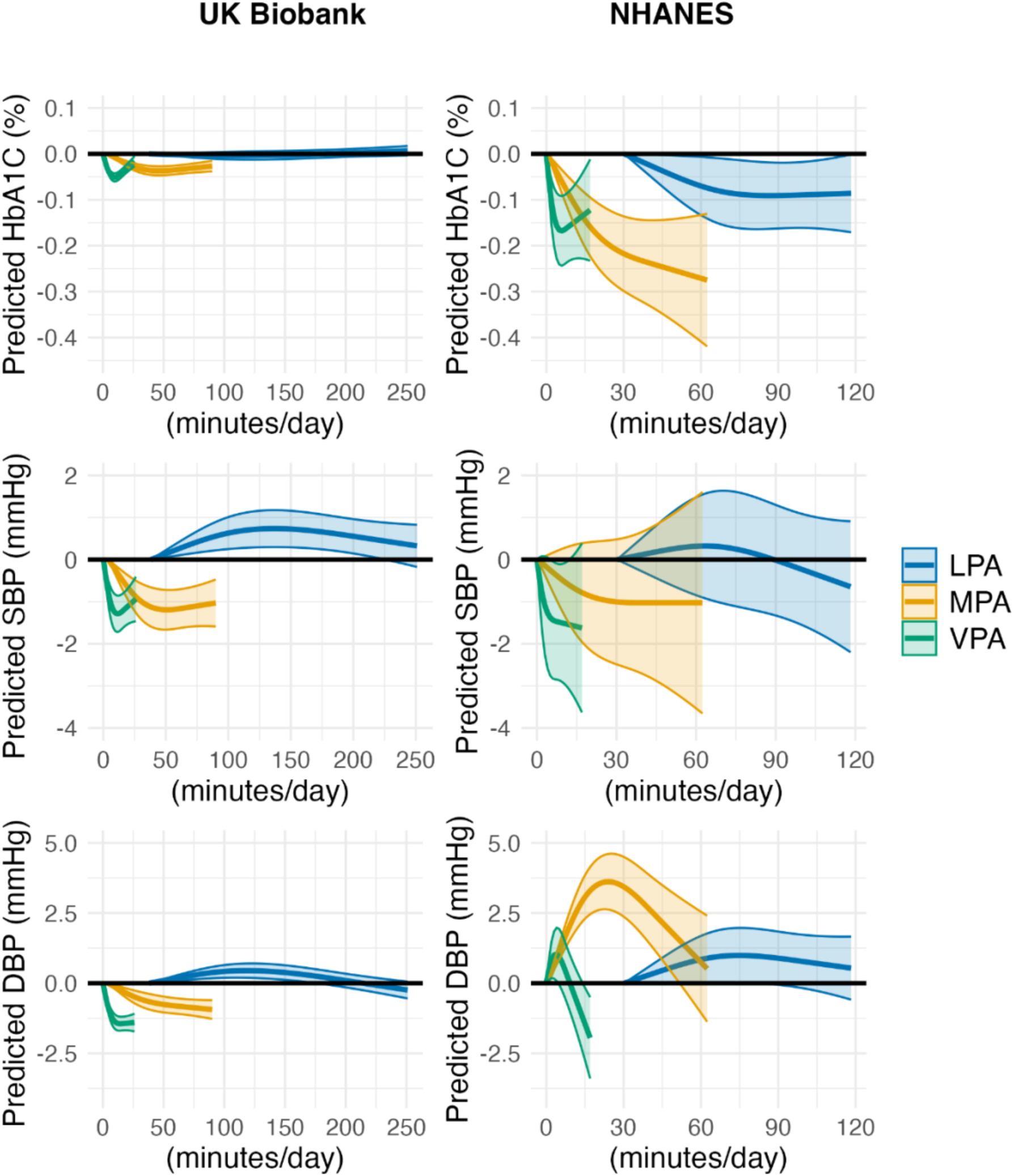
Associations of daily duration of light, moderate, and vigorous physical activity with glycaemic and blood pressure markers (hemoglobin A1c, systolic blood pressure, and diastolic blood pressure) in UK Biobank and NHANES. Models were estimated using restricted cubic splines with knots at the 10th, 50th, and 90th percentiles of each activity intensity distribution. Predicted z-scores are adjusted for age, sex, education level, smoking status, alcohol consumption, fruit and vegetable intake, previous CVD, family history of CVD, sleep duration, medication usage, and ethnicity. Shaded areas indicate 95% confidence intervals. All biomarkers were truncated at the 2.5th and 97.5th percentiles to minimize influence from outliers.

In UKBB, MPA and VPA were associated with lower SBP and DBP, whereas LPA was associated with a statistically significant higher SBP and showed no significant association with DBP (Figure 4). In NHANES, VPA was associated with lower SBP, with an estimated difference of −0.32 mmHg per minute, while LPA and MPA showed no significant association (Figure 4). Both VPA and MPA were associated with higher DBP in NHANES.

### Sensitivity and additional analysis

We performed several sensitivity investigations to evaluate the robustness of associations between PA intensities and composite cardiometabolic risk scores. First, we conducted sex-stratified analyses in both UKBB and NHANES (Supplementary figure 2). This was undertaken because previous studies have demonstrated sex differences in both PA patterns and cardiometabolic risk profiles, which may modify the strength and direction of PA-CMD associations ^47–49^. Second, we performed a sensitivity analysis excluding participants with poor or fair self-rated health to assess potential bias arising from baseline health status (Supplementary figure 3) ^31–34^. Third, we conducted an additional sensitivity analysis in the NHANES cohort restricted to participants aged 40-69 years to improve comparability of age distributions with UKBB (Supplementary figure 4). In addition, we conducted sensitivity analyses using raw, unweighted data to examine whether the observed patterns were influenced by weighting approaches. These unweighted models allow assessment of whether the relative shape, direction, and ordering of PA-CMD associations are preserved without weighting (Supplementary figure 5).

Across all sensitivity analyses, the associations between PA intensities and composite cardiometabolic z-scores were largely consistent with our primary findings. These sensitivity models incorporated the same covariate adjustments as the primary analyses.

## DISCUSSION

To our knowledge, this study provides the first head-to-head comparison of associations of accelerometer-measured PA and cardiometabolic health profiles in 2 major wearables-based studies. Together, these datasets offer an opportunity to examine how PA-CMD associations operate across populations with markedly different demographic, socioeconomic, and behavioural profiles. Across both cohorts, higher PA levels were consistently associated with more favourable cardiometabolic profile, with the strongest associations observed for VPA. Each minute of VPA was associated with more favourable composite cardiometabolic z-scores, with estimated differences of −0.027 in UKBB and −0.017 in NHANES. Associations for MPA and LPA were in same direction but smaller in magnitude.

Similar gradients were evident across individual markers: VPA showed the strongest associations with BMI, waist circumference, HDL, and SBP in both cohorts. In NHANES, 5 additional minutes/day of VPA was associated with approximately +1.6 mg/dL higher HDL, −1.6 kg/m² lower BMI, and −5.8 cm lower waist circumference. While causal inference is not possible in this cross-sectional design, these associations are directionally consistent with evidence that higher-intensity activity is linked to higher energy expenditure and more favourable adiposity and lipid profiles ^6, 7, 50, 51^.

Importantly, the relative magnitude of associations varied by cohort. NHANES participants showed stronger associations of LPA and MPA with cardiometabolic health, and larger effect sizes for VPA on adiposity markers, compared with UKBB. For instance, the per-minute reductions in BMI (−0.33 vs. −0.19 kg/m²) and waist circumference (−1.17 vs. −0.51 cm) in NHANES were nearly twice those observed in UKBB. Similarly, HbA1c reductions were more pronounced in NHANES. When contextualized against WHO-recommended activity durations ^8^, LPA and MPA in NHANES were associated with lower HbA1c: 0.06% for LPA, and 0.14% for MPA, whereas comparable exposures in UKBB were associated with statistically non-significant differences. These differences likely reflect variations in baseline activity distribution and demographic characteristics between cohorts ^23, 52^. UKBB participants are more socioeconomically advantaged, less obese, less likely to smoke or drink, and report fewer chronic health conditions ^23, 28, 29, 37^. In contrast, NHANES is designed to represent the full non-institutionalised U.S. population and therefore captures a higher burden of unhealthy behaviours and clustered CMD risk, particularly among ethnic-minority and socioeconomically disadvantaged groups ^22, 52^. Ethnic minority groups and individuals of lower socioeconomic status face disproportionately higher CVD risk due to greater prevalence of obesity, hypertension, and diabetes, compounded by socioeconomic barriers that limit access to healthcare and healthy lifestyle resources ^53^. Prior evidence indicates that individuals with elevated baseline risk derive disproportionately greater benefits from PA ^9, 10, 54–57^, which is consistent with our findings. However, we should interpret these findings cautiously, as differences in baseline adiposity, and population characteristics likely contribute to the larger effect estimates in NHANES, rather than implying that very small amounts of VPA translate directly into large changes in body composition. By contrast, in UKBB, higher baseline PA engagement and overall better cardiometabolic health may have attenuated the magnitude of observed associations, as the potential for further improvement was more limited ^58^. Our findings therefore highlight the importance of tailoring recommendations to population context, with higher-risk groups potentially showing stronger PA-CMD associations.

Beyond the overall gradient of VPA showing the strongest associations, we observed several biomarker-specific patterns deviated from this trend. For triglycerides, VPA showed the strongest inverse associations in UKBB, whereas in NHANES, MPA was more strongly associated with lower triglyceride levels. This divergence may partly reflect the markedly lower VPA exposure in NHANES, which could have reduced statistical power to detect robust VPA-triglyceride associations. BP findings were similarly heterogenous. In UKBB, both MPA and VPA were inversely associated with SBP and DBP, whereas in NHANES only SBP showed significant inverse associations with VPA. Unexpectedly, both MPA and VPA were positively associated with DBP in NHANES. These findings may be explained by underlying differences in baseline cardiovascular risk, use of antihypertensive medications, or unmeasured behavioural confounders that influence BP regulation ^23, 52, 59–63^.

Together, these findings suggest that while VPA shows the strongest associations with favourable cardiometabolic profiles, the most effective PA is that which people are able and willing to perform. In populations where VPA is less feasible due to lower baseline cardiorespiratory fitness, regular engagement in LPA or MPA may provide a more realistic and still effective strategy for improving cardiometabolic outcomes ^64, 65^. More broadly, these results highlight that in epidemiological studies, interpretation must account for the demographic and health profile of participants, as these factors may influence the observed associations.

### Implications

Our findings offer a more nuanced understanding of how cohort demographic and health profiles are associated with variation in the PA-CMD relationship. The more pronounced PA-CMD associations observed in NHANES, a cohort with greater socioeconomic disadvantage, higher cardiometabolic risk, and greater ethnic diversity, suggest that PA-CMD gradients vary systematically across populations rather than reflecting a single universal pattern. These differences underscore the need for caution when generalizing PA-CMD associations derived from healthier or more socioeconomically advantaged cohorts to broader populations.

The contrast between NHANES and UKK also highlights the relevance of extending this comparative work to low- and middle-income country (LMIC) settings, where socioeconomic disadvantage, limited healthcare access, and higher cardiometabolic disease burdens are common. In many LMIC settings, socioeconomic disadvantage, limited healthcare access, and higher CMD burdens are widespread, yet PA remains underutilized as a preventive and therapeutic tool. Conducting similar analyses in LMICs would help clarify how demographic and health profiles shape PA-CMD associations across diverse global contexts, and whether observed gradients differ in magnitude or form under substantially different social and environmental conditions.

More broadly, our results may inform precision medicine and public health research by characterizing heterogeneity in PA-CMD associations across populations with differing demographic, lifestyle, and baseline health profiles. By documenting variation in the strength and shape of these associations across cohorts, our findings provide empirical context for stratification and hypothesis generation in future studies, including trials designed to test whether effectiveness of PA interventions differ by baseline risk or individual characteristics. Consistent with prior work, individual factors such as tolerance, social support, activity limitations, and participation restrictions may be relevant considerations when designing and interpreting such studies ^66^.

### Strengths and Limitations

Key strengths of this study include the use of accelerometry to capture PA continuously and objectively, reducing measurement error compared with self-reported PA ^14, 67^. We also applied harmonized exposure definitions and analytic approaches across two large, independent population-based cohorts. This design strengthens comparability of associations between UKBB and NHANES. In addition, both cohorts provided detailed demographic, lifestyle, and clinical covariate data. This allowed us to adjust for a broad set of covariates when estimating dose-response PA-CMD associations.

Despite these strengths, several limitations must be considered when interpreting the findings. The observational cross-sectional design of our study limits our ability to infer causality. Additionally, notable differences in data collection timelines between cohorts could potentially impact direct comparisons. In NHANES, biomarker and accelerometry data were collected simultaneously, whereas in UKBB, baseline demographic and biomarker measurements were obtained during 2006–2010 and accelerometry data were collected subsequently during 2013–2015, introducing potential discrepancies.

## CONCLUSION

This study provides the first cross-cohort comparison of accelerometer-measured PA and CMD markers in UKBB and NHANES, demonstrating cross-country differences in CMD profiles and PA-CMD patterns. Both cohorts demonstrated consistent associations between higher PA, particularly VPA, and more favourable cardiometabolic status. The stronger PA-CMD associations observed in NHANES may indicate that the magnitude of associations may vary by population context, including baseline PA levels and CMD risk. Together, these findings reinforce the robustness of PA-CMD associations across cohorts from different counties and provide a foundation for future work exploring population-specific determinants.

## List of abbreviations

BMI (body mass index), BP (blood pressure), CMD (cardiometabolic diseases), CVD (cardiovascular disease), DBP (diastolic blood pressure), HbA1c (hemoglobin A1c), HDL (high-density lipoprotein cholesterol), IPW (inverse probability weighting), LDL (low-density lipoprotein cholesterol), LPA (light physical activity), MPA (moderate physical activity), NHANES (National Health and Nutrition Examination Survey), PA (physical activity), RF (random forest), SBP (systolic blood pressure), UKBB (UK Biobank), VPA (vigorous physical activity), VIF (variance inflation factor).

## Declaration

### Ethic approval and consent to participate

In UKBB, ethical approval for data collection was obtained from the North West Multi-Centre Research Ethics Committee. The NHANES protocol was approved by the US NHANES institutional review board and National Center for Health Statistics Research ethics review board. All participants provided written informed consent.

### Consent for publication

Not applicable.

### Availability of data and materials

NHANES data are available at www.cdc.gov/nchs/nhis/index.htm, and data from UK Biobank are available on application at www.ukbiobank.ac.uk/register-apply.

### Competing interests

We declare no competing interests.

### Author’s contributions

CW, RKB, NAK, and MNA were major contributors to the study design, data analysis, drafting of the manuscript, and manuscript revision. All authors read and approved the final manuscript.

## Supplementary Material

**Supplementary Table 1.** Harmonized assessment of blood biomarkers in UK Biobank and NHANES.

|  | *Harmonized construct* | *UKBB* | *NHANES* |
|---|---|---|---|
| *Blood sample collection* |  | Phlebotomists or nurses collected fasting venous blood samples | Phlebotomists collected fasting venous blood samples |
| *HbA1c* | Continuous measure (%) | Measured by HPLC analysis on a Bio-Rad VARIANT II Turbo | Measured by HPLC analysis on a Tosoh G8 Glycohemoglobin Analyzer |
| *HDL* | Continuous measure (mg/dL) | Measured by enzyme immunoinhibition analysis on a Beckman Coulter AU5800 | Measured by direct immunoassay on a Roche/Chemistry Cobas 6000 Analyzer |
| *LDL* | Continuous measure (mg/dL) | Measured by enzymatic protective selection analysis on a Beckman Coulter AU5800 | Derived from the Friedewald calculation: [LDL-cholesterol] = [total cholesterol] – [HDL-cholesterol] – [triglycerides/5] |
| *Triglycerides* | Continuous measure (mg/dL) | Measured by GPO-POD analysis on a Beckman Coulter AU5800 | Measured by a two-reagent, endpoint enzymatic assay on a Roche Modular P Chemistry Analyzer |
| *All biomarkers were assessed using fasting venous blood samples. Assays used in each cohort were selected to best align with standardized protocols for lipid and glycemic profiling. LDL levels in NHANES were not directly measured but estimated using the Friedewald equation, which may introduce variability when triglyceride levels are elevated.* |  |  |  |

**Supplementary Table 2.**
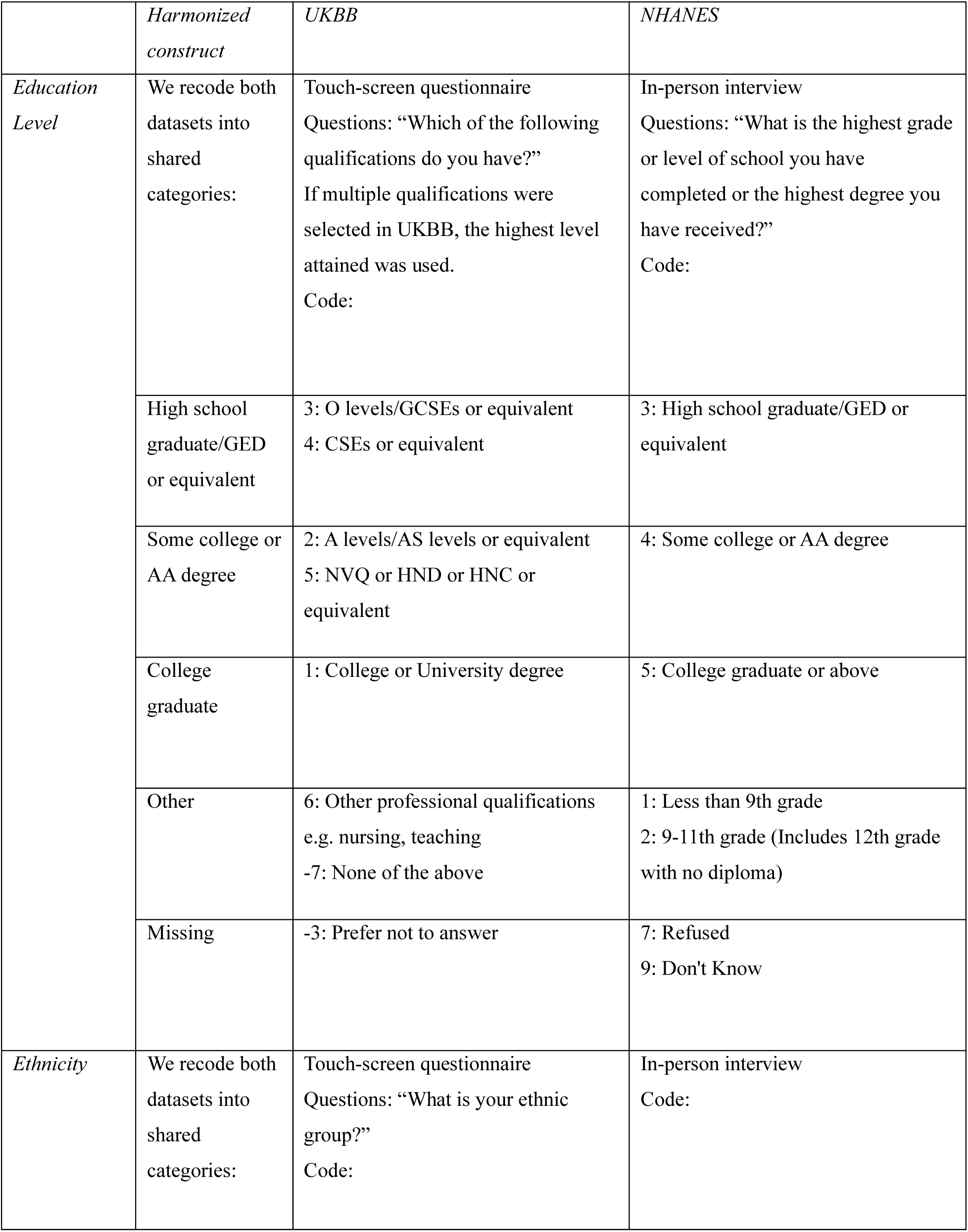
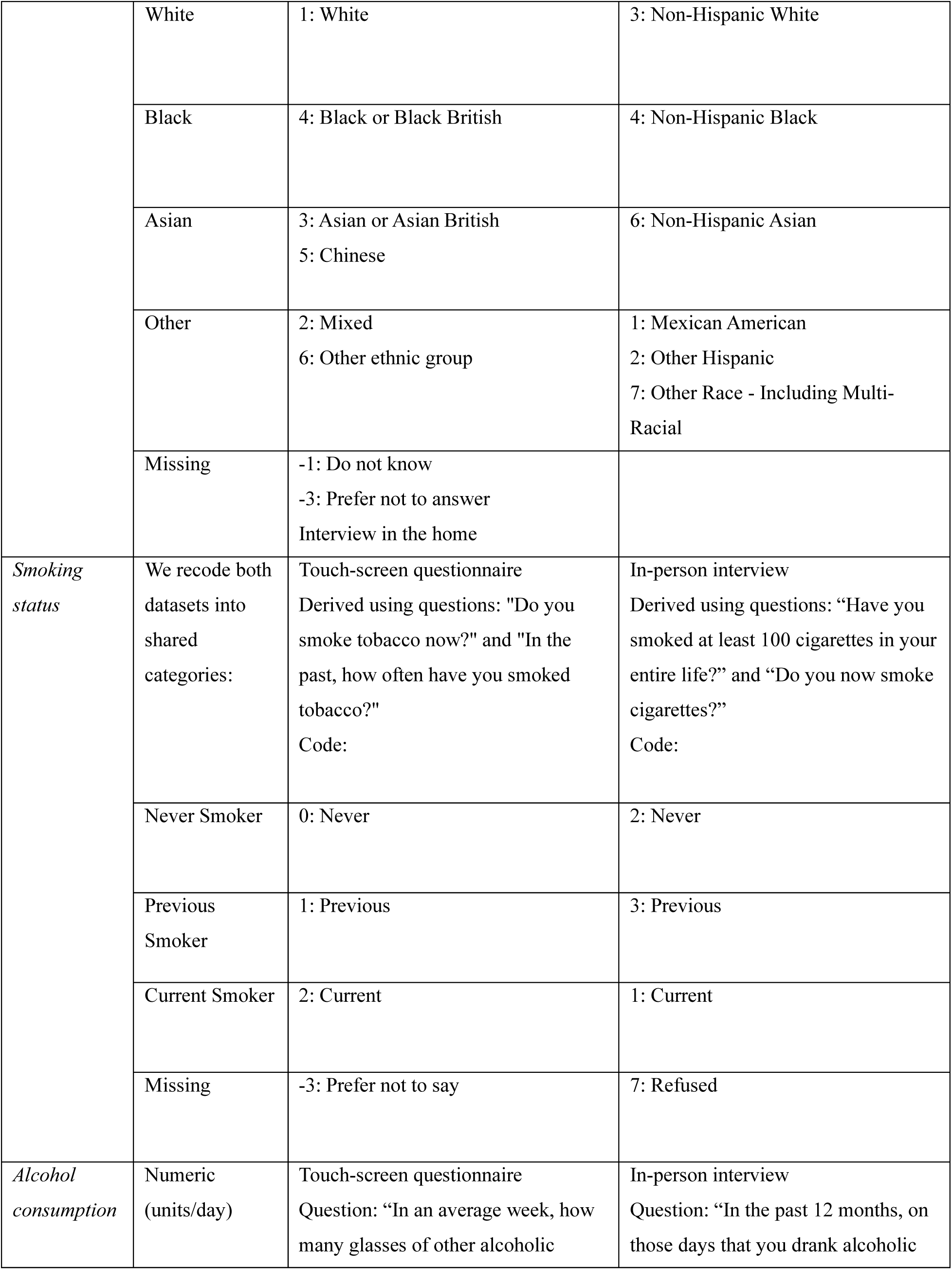
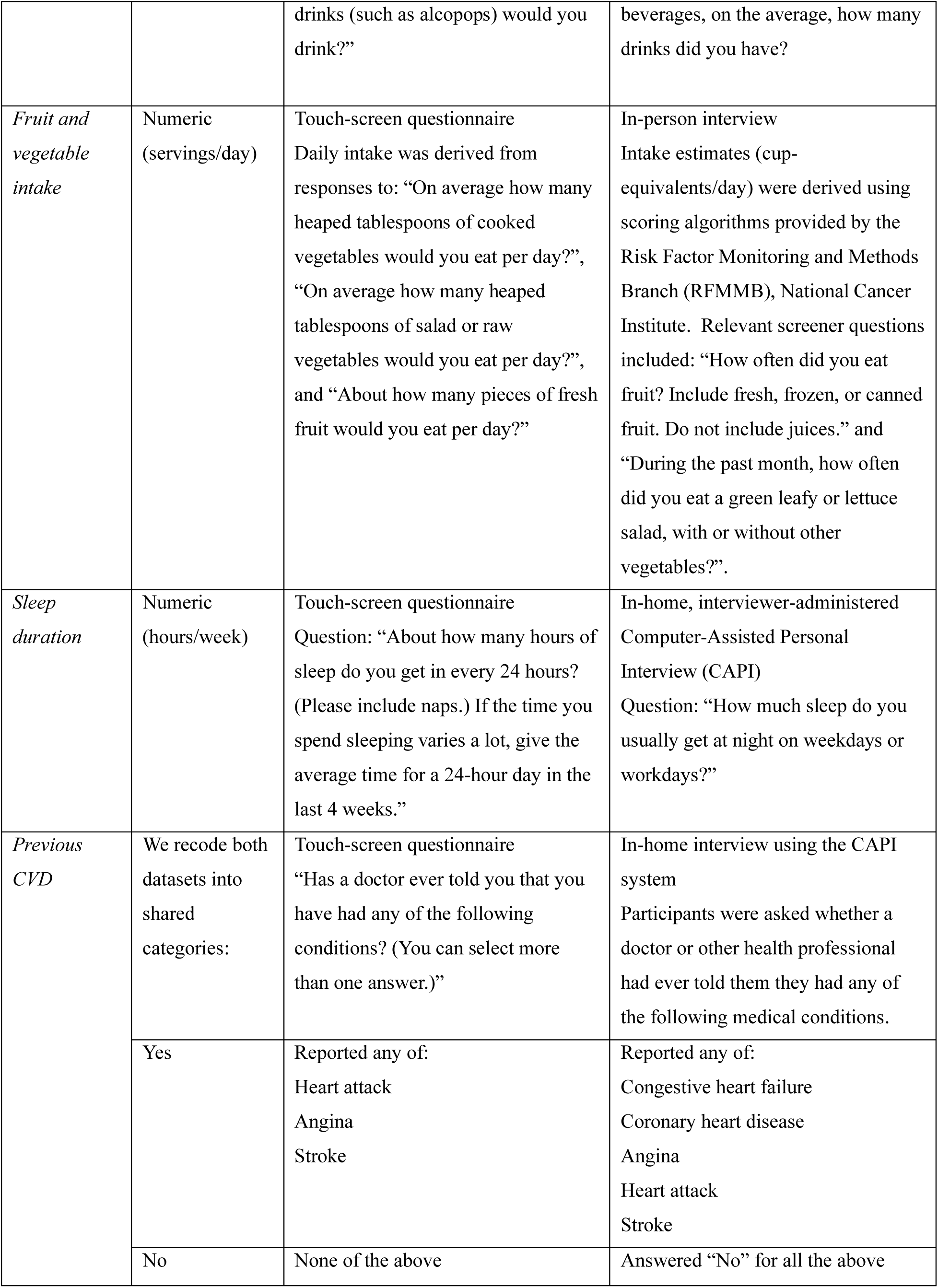
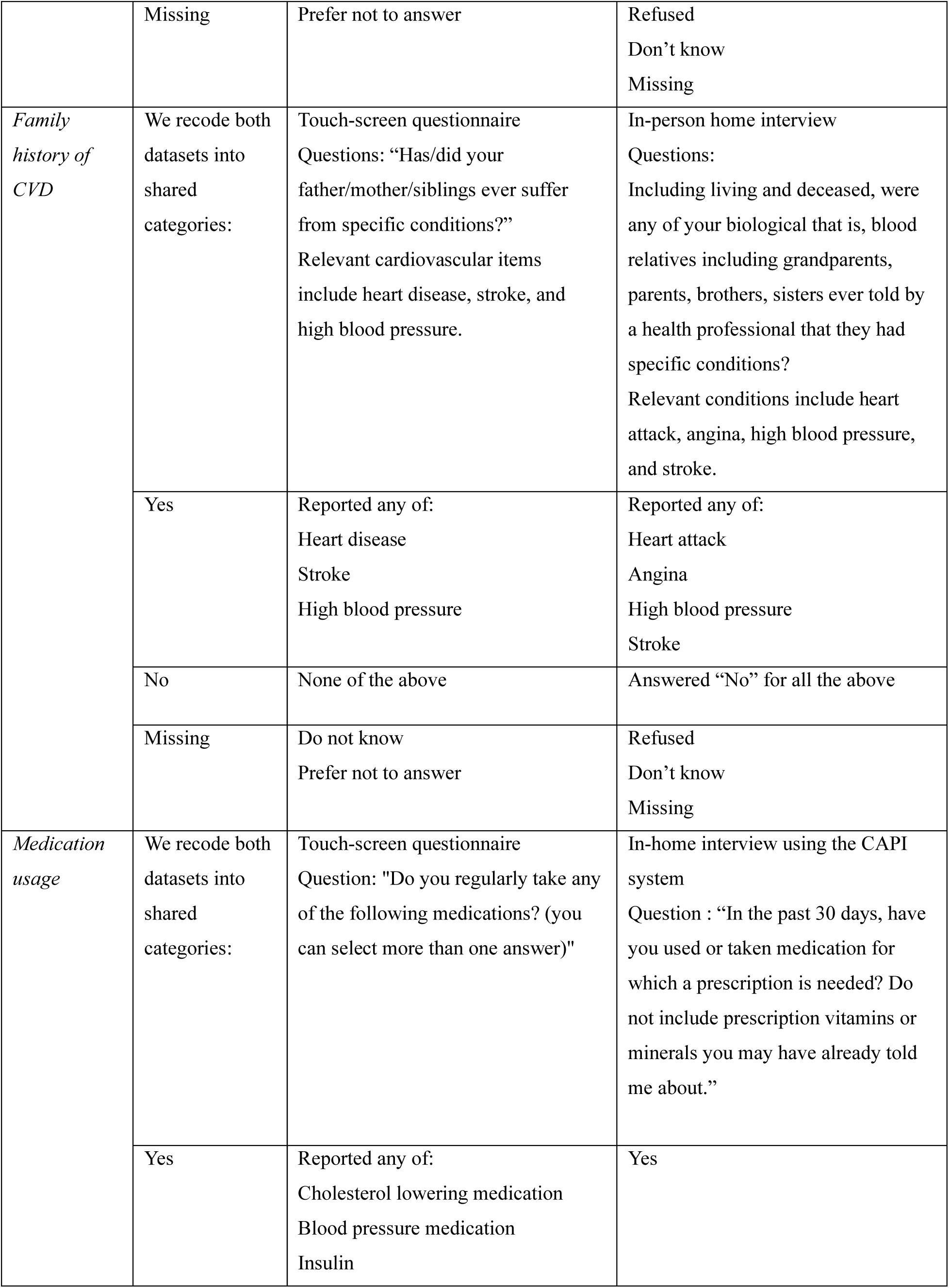
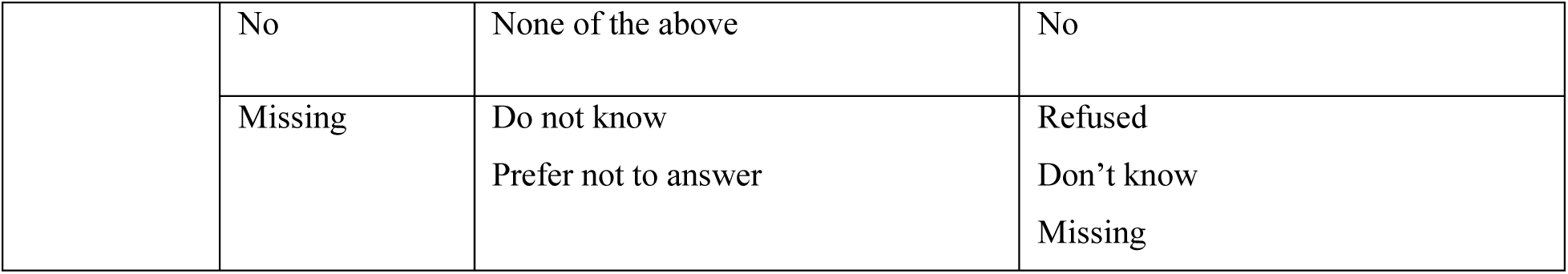
Harmonized assessment of covariates in UK Biobank and NHANES.

|  | *Harmonized construct* | *UKBB* | *NHANES* |
|---|---|---|---|
| *Education Level* | We recode both datasets into shared categories: | Touch-screen questionnaire<br>Questions: “Which of the following qualifications do you have?”<br>If multiple qualifications were selected in UKBB, the highest level attained was used.<br>Code: | In-person interview<br>Questions: “What is the highest grade or level of school you have completed or the highest degree you have received?”<br>Code: |
|  | High school graduate/GED or equivalent | 3: O levels/GCSEs or equivalent<br>4: CSEs or equivalent | 3: High school graduate/GED or equivalent |
|  | Some college or AA degree | 2: A levels/AS levels or equivalent<br>5: NVQ or HND or HNC or equivalent | 4: Some college or AA degree |
|  | College graduate | 1: College or University degree | 5: College graduate or above |
|  | Other | 6: Other professional qualifications e.g. nursing, teaching<br>-7: None of the above | 1: Less than 9th grade<br>2: 9-11th grade (Includes 12th grade with no diploma) |
|  | Missing | -3: Prefer not to answer | 7: Refused<br>9: Don't Know |
| *Ethnicity* | We recode both datasets into shared categories: | Touch-screen questionnaire<br>Questions: “What is your ethnic group?”<br>Code: | In-person interview<br>Code: |
|  | White | 1: White | 3: Non-Hispanic White |
|  | Black | 4: Black or Black British | 4: Non-Hispanic Black |
|  | Asian | 3: Asian or Asian British<br>5: Chinese | 6: Non-Hispanic Asian |
|  | Other | 2: Mixed<br>6: Other ethnic group | 1: Mexican American<br>2: Other Hispanic<br>7: Other Race - Including Multi-Racial |
|  | Missing | -1: Do not know<br>-3: Prefer not to answer<br>Interview in the home |  |
| *Smoking status* | We recode both datasets into shared categories: | Touch-screen questionnaire<br>Derived using questions: "Do you smoke tobacco now?" and "In the past, how often have you smoked tobacco?"<br>Code: | In-person interview<br>Derived using questions: “Have you smoked at least 100 cigarettes in your entire life?” and “Do you now smoke cigarettes?”<br>Code: |
|  | Never Smoker | 0: Never | 2: Never |
|  | Previous Smoker | 1: Previous | 3: Previous |
|  | Current Smoker | 2: Current | 1: Current |
|  | Missing | -3: Prefer not to say | 7: Refused |
| *Alcohol consumption* | Numeric (units/day) | Touch-screen questionnaire<br>Question: “In an average week, how many glasses of other alcoholic drinks (such as alcopops) would you drink?” | In-person interview<br>Question: “In the past 12 months, on those days that you drank alcoholic beverages, on the average, how many drinks did you have? |
| *Fruit and vegetable intake* | Numeric (servings/day) | Touch-screen questionnaire<br>Daily intake was derived from responses to: “On average how many heaped tablespoons of cooked vegetables would you eat per day?”, “On average how many heaped tablespoons of salad or raw vegetables would you eat per day?”, and “About how many pieces of fresh fruit would you eat per day?” | In-person interview<br>Intake estimates (cup-equivalents/day) were derived using scoring algorithms provided by the Risk Factor Monitoring and Methods Branch (RFMMB), National Cancer Institute. Relevant screener questions included: “How often did you eat fruit? Include fresh, frozen, or canned fruit. Do not include juices.” and “During the past month, how often did you eat a green leafy or lettuce salad, with or without other vegetables?”. |
| *Sleep duration* | Numeric (hours/week) | Touch-screen questionnaire<br>Question: “About how many hours of sleep do you get in every 24 hours? (Please include naps.) If the time you spend sleeping varies a lot, give the average time for a 24-hour day in the last 4 weeks.” | In-home, interviewer-administered Computer-Assisted Personal Interview (CAPI)<br>Question: “How much sleep do you usually get at night on weekdays or workdays?” |
| *Previous CVD* | We recode both datasets into shared categories: | Touch-screen questionnaire<br>“Has a doctor ever told you that you have had any of the following conditions? (You can select more than one answer.)” | In-home interview using the CAPI system<br>Participants were asked whether a doctor or other health professional had ever told them they had any of the following medical conditions. |
|  | Yes | Reported any of:<br>Heart attack<br>Angina<br>Stroke | Reported any of:<br>Congestive heart failure<br>Coronary heart disease<br>Angina<br>Heart attack<br>Stroke |
|  | No | None of the above | Answered “No” for all the above |
|  | Missing | Prefer not to answer | Refused<br>Don’t know<br>Missing |
| *Family history of CVD* | We recode both datasets into shared categories: | Touch-screen questionnaire<br>Questions: “Has/did your father/mother/siblings ever suffer from specific conditions?”<br>Relevant cardiovascular items include heart disease, stroke, and high blood pressure. | In-person home interview<br>Questions:<br>Including living and deceased, were any of your biological that is, blood relatives including grandparents, parents, brothers, sisters ever told by a health professional that they had specific conditions?<br>Relevant conditions include heart attack, angina, high blood pressure, and stroke. |
|  | Yes | Reported any of:<br>Heart disease<br>Stroke<br>High blood pressure | Reported any of:<br>Heart attack<br>Angina<br>High blood pressure<br>Stroke |
|  | No | None of the above | Answered “No” for all the above |
|  | Missing | Do not know<br>Prefer not to answer | Refused<br>Don’t know<br>Missing |
| *Medication usage* | We recode both datasets into shared categories: | Touch-screen questionnaire<br>Question: "Do you regularly take any of the following medications? (you can select more than one answer)" | In-home interview using the CAPI system<br>Question : “In the past 30 days, have you used or taken medication for which a prescription is needed? Do not include prescription vitamins or minerals you may have already told me about.” |
|  | Yes | Reported any of:<br>Cholesterol lowering medication<br>Blood pressure medication<br>Insulin | Yes |
|  | No | None of the above | No |
|  | Missing | Do not know<br>Prefer not to answer | Refused<br>Don’t know<br>Missing |

**Supplementary Table 3.**
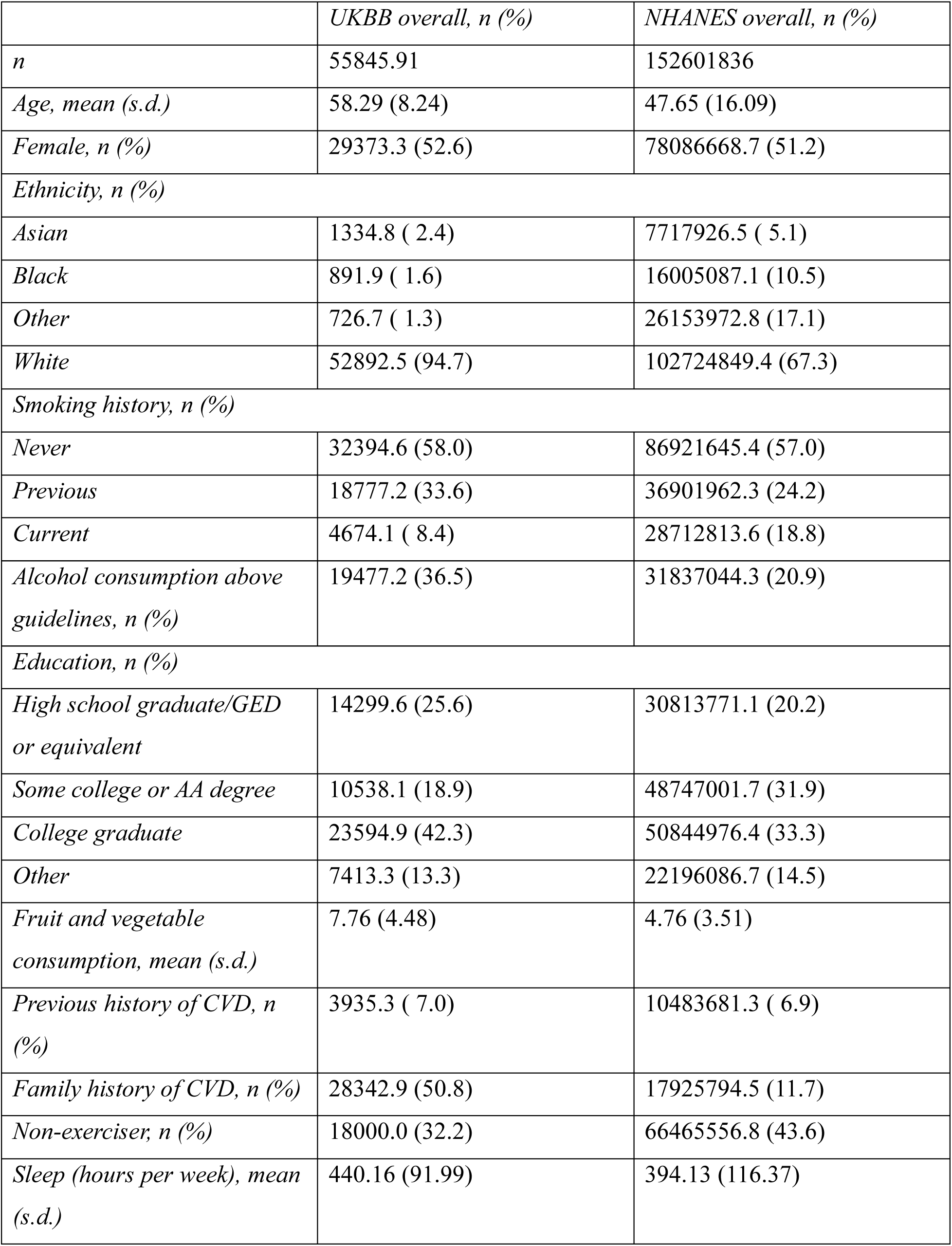
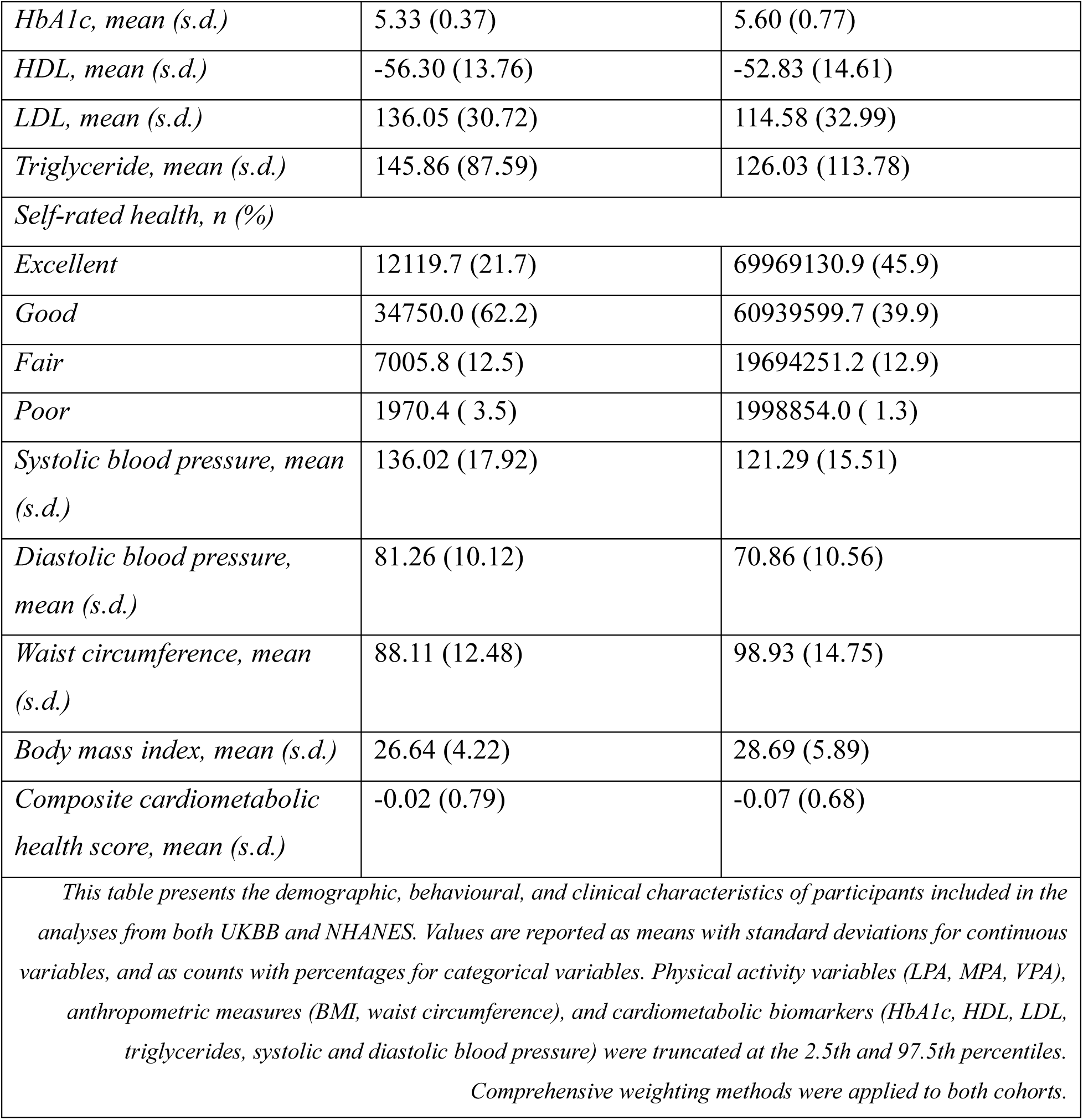
Baseline characteristics of participants in UK Biobank and NHANES.

**Supplementary Table 4.**
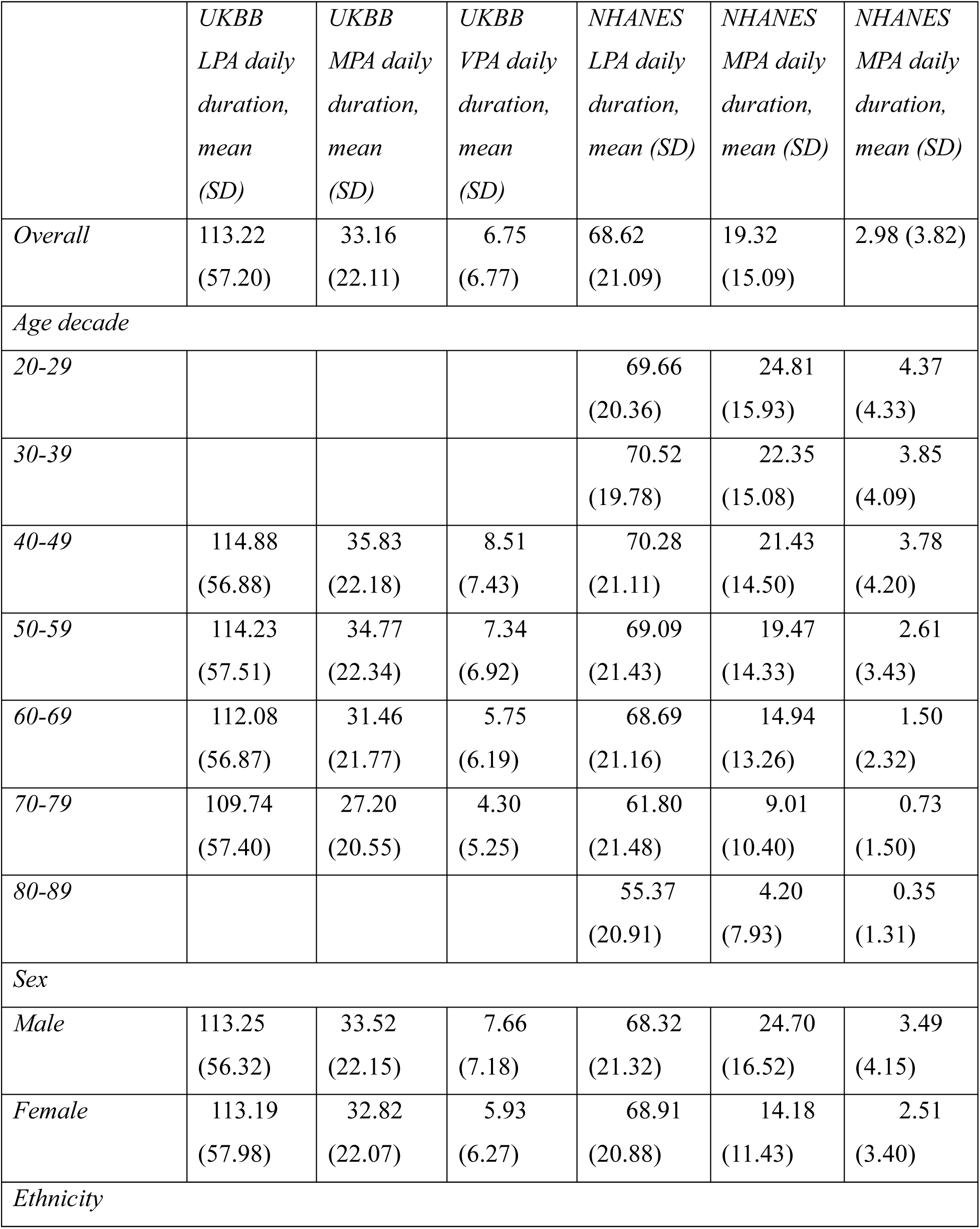
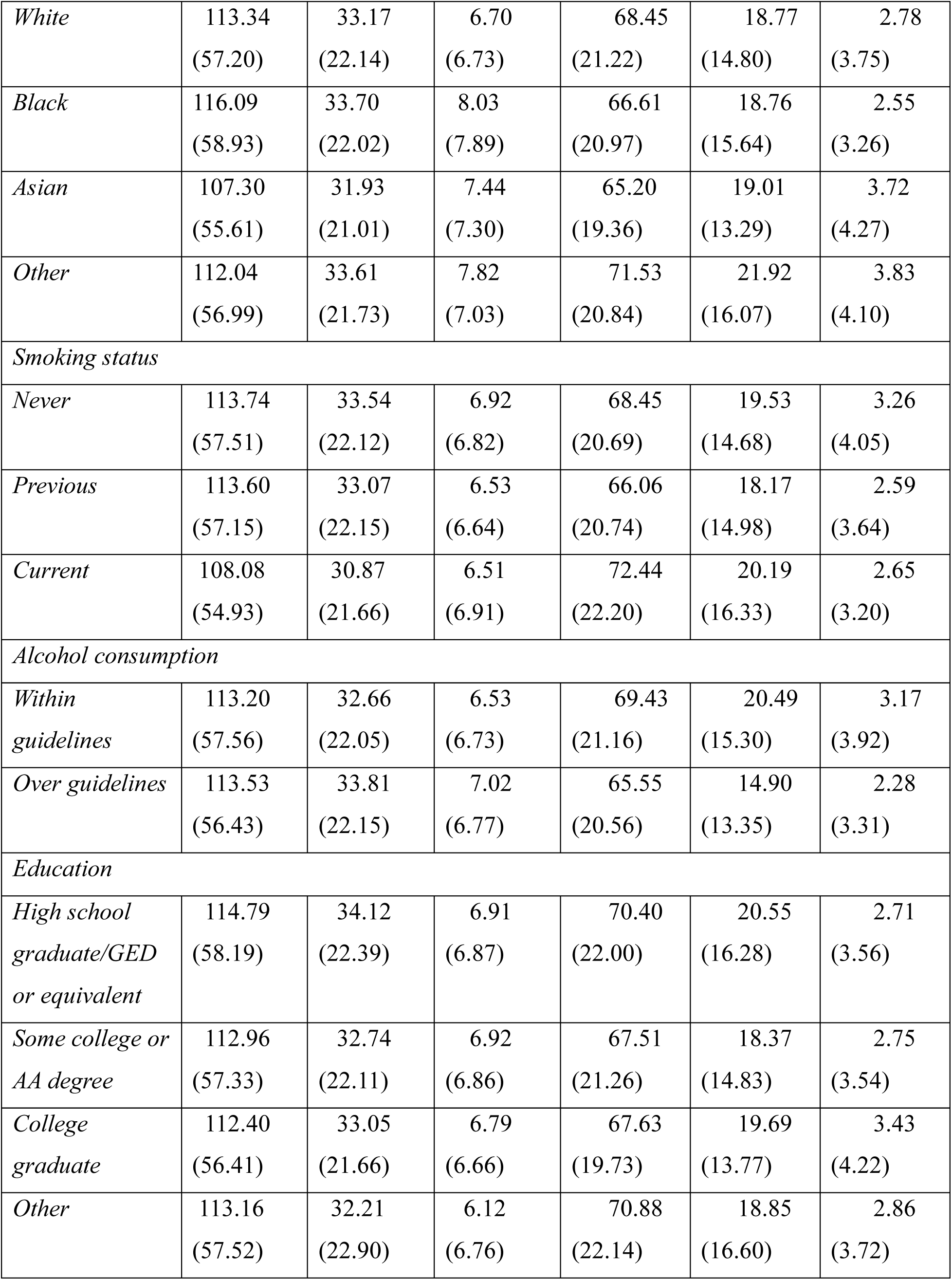
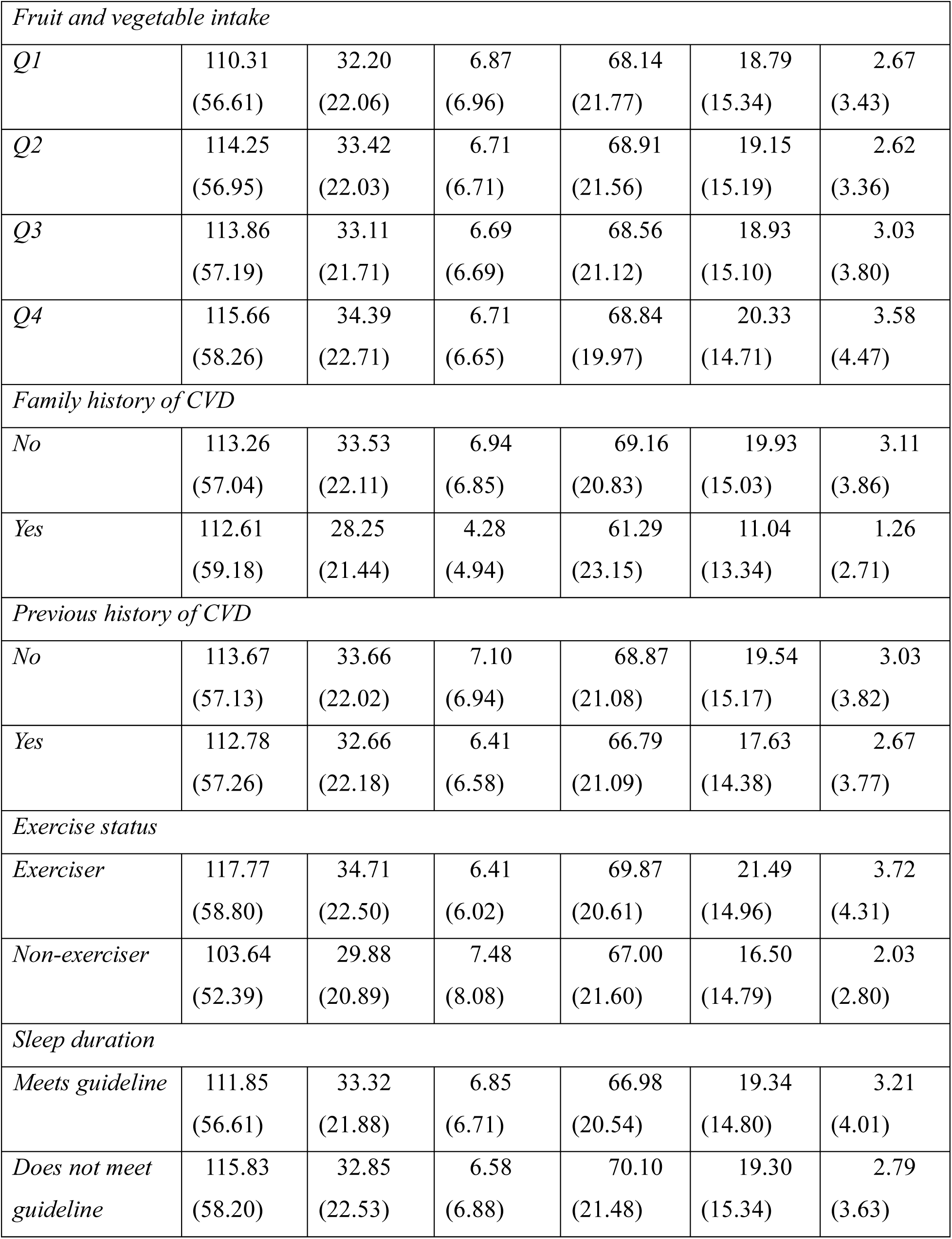
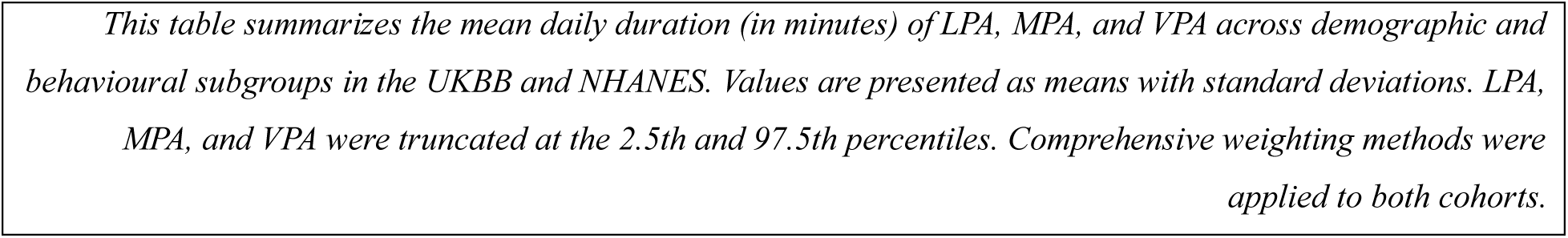
Average daily duration of physical activity by demographic and lifestyle characteristics in UK Biobank and NHANES.

|  | *UKBB LPA daily duration, mean (SD)* | *UKBB MPA daily duration, mean (SD)* | *UKBB VPA daily duration, mean (SD)* | *NHANES LPA daily duration, mean (SD)* | *NHANES MPA daily duration, mean (SD)* | *NHANES MPA daily duration, mean (SD)* |
|---|---|---|---|---|---|---|
| *Overall* | 113.22 (57.20) | 33.16 (22.11) | 6.75 (6.77) | 68.62 (21.09) | 19.32 (15.09) | 2.98 (3.82) |
| *Age decade* |  |  |  |  |  |  |
| *20-29* |  |  |  | 69.66 (20.36) | 24.81 (15.93) | 4.37 (4.33) |
| *30-39* |  |  |  | 70.52 (19.78) | 22.35 (15.08) | 3.85 (4.09) |
| *40-49* | 114.88 (56.88) | 35.83 (22.18) | 8.51 (7.43) | 70.28 (21.11) | 21.43 (14.50) | 3.78 (4.20) |
| *50-59* | 114.23 (57.51) | 34.77 (22.34) | 7.34 (6.92) | 69.09 (21.43) | 19.47 (14.33) | 2.61 (3.43) |
| *60-69* | 112.08 (56.87) | 31.46 (21.77) | 5.75 (6.19) | 68.69 (21.16) | 14.94 (13.26) | 1.50 (2.32) |
| *70-79* | 109.74 (57.40) | 27.20 (20.55) | 4.30 (5.25) | 61.80 (21.48) | 9.01 (10.40) | 0.73 (1.50) |
| *80-89* |  |  |  | 55.37 (20.91) | 4.20 (7.93) | 0.35 (1.31) |
| *Sex* |  |  |  |  |  |  |
| *Male* | 113.25 (56.32) | 33.52 (22.15) | 7.66 (7.18) | 68.32 (21.32) | 24.70 (16.52) | 3.49 (4.15) |
| *Female* | 113.19 (57.98) | 32.82 (22.07) | 5.93 (6.27) | 68.91 (20.88) | 14.18 (11.43) | 2.51 (3.40) |
| *Ethnicity* |  |  |  |  |  |  |
| *White* | 113.34 (57.20) | 33.17 (22.14) | 6.70 (6.73) | 68.45 (21.22) | 18.77 (14.80) | 2.78 (3.75) |
| *Black* | 116.09 (58.93) | 33.70 (22.02) | 8.03 (7.89) | 66.61 (20.97) | 18.76 (15.64) | 2.55 (3.26) |
| *Asian* | 107.30 (55.61) | 31.93 (21.01) | 7.44 (7.30) | 65.20 (19.36) | 19.01 (13.29) | 3.72 (4.27) |
| *Other* | 112.04 (56.99) | 33.61 (21.73) | 7.82 (7.03) | 71.53 (20.84) | 21.92 (16.07) | 3.83 (4.10) |
| *Smoking status* |  |  |  |  |  |  |
| *Never* | 113.74 (57.51) | 33.54 (22.12) | 6.92 (6.82) | 68.45 (20.69) | 19.53 (14.68) | 3.26 (4.05) |
| *Previous* | 113.60 (57.15) | 33.07 (22.15) | 6.53 (6.64) | 66.06 (20.74) | 18.17 (14.98) | 2.59 (3.64) |
| *Current* | 108.08 (54.93) | 30.87 (21.66) | 6.51 (6.91) | 72.44 (22.20) | 20.19 (16.33) | 2.65 (3.20) |
| *Alcohol consumption* |  |  |  |  |  |  |
| *Within guidelines* | 113.20 (57.56) | 32.66 (22.05) | 6.53 (6.73) | 69.43 (21.16) | 20.49 (15.30) | 3.17 (3.92) |
| *Over guidelines* | 113.53 (56.43) | 33.81 (22.15) | 7.02 (6.77) | 65.55 (20.56) | 14.90 (13.35) | 2.28 (3.31) |
| *Education* |  |  |  |  |  |  |
| *High school graduate/GED or equivalent* | 114.79 (58.19) | 34.12 (22.39) | 6.91 (6.87) | 70.40 (22.00) | 20.55 (16.28) | 2.71 (3.56) |
| *Some college or AA degree* | 112.96 (57.33) | 32.74 (22.11) | 6.92 (6.86) | 67.51 (21.26) | 18.37 (14.83) | 2.75 (3.54) |
| *College graduate* | 112.40 (56.41) | 33.05 (21.66) | 6.79 (6.66) | 67.63 (19.73) | 19.69 (13.77) | 3.43 (4.22) |
| *Other* | 113.16 (57.52) | 32.21 (22.90) | 6.12 (6.76) | 70.88 (22.14) | 18.85 (16.60) | 2.86 (3.72) |
| *Fruit and vegetable intake* |  |  |  |  |  |  |
| *Q1* | 110.31 (56.61) | 32.20 (22.06) | 6.87 (6.96) | 68.14 (21.77) | 18.79 (15.34) | 2.67 (3.43) |
| *Q2* | 114.25 (56.95) | 33.42 (22.03) | 6.71 (6.71) | 68.91 (21.56) | 19.15 (15.19) | 2.62 (3.36) |
| *Q3* | 113.86 (57.19) | 33.11 (21.71) | 6.69 (6.69) | 68.56 (21.12) | 18.93 (15.10) | 3.03 (3.80) |
| *Q4* | 115.66 (58.26) | 34.39 (22.71) | 6.71 (6.65) | 68.84 (19.97) | 20.33 (14.71) | 3.58 (4.47) |
| *Family history of CVD* |  |  |  |  |  |  |
| *No* | 113.26 (57.04) | 33.53 (22.11) | 6.94 (6.85) | 69.16 (20.83) | 19.93 (15.03) | 3.11 (3.86) |
| *Yes* | 112.61 (59.18) | 28.25 (21.44) | 4.28 (4.94) | 61.29 (23.15) | 11.04 (13.34) | 1.26 (2.71) |
| *Previous history of CVD* |  |  |  |  |  |  |
| *No* | 113.67 (57.13) | 33.66 (22.02) | 7.10 (6.94) | 68.87 (21.08) | 19.54 (15.17) | 3.03 (3.82) |
| *Yes* | 112.78 (57.26) | 32.66 (22.18) | 6.41 (6.58) | 66.79 (21.09) | 17.63 (14.38) | 2.67 (3.77) |
| *Exercise status* |  |  |  |  |  |  |
| *Exerciser* | 117.77 (58.80) | 34.71 (22.50) | 6.41 (6.02) | 69.87 (20.61) | 21.49 (14.96) | 3.72 (4.31) |
| *Non-exerciser* | 103.64 (52.39) | 29.88 (20.89) | 7.48 (8.08) | 67.00 (21.60) | 16.50 (14.79) | 2.03 (2.80) |
| *Sleep duration* |  |  |  |  |  |  |
| *Meets guideline* | 111.85 (56.61) | 33.32 (21.88) | 6.85 (6.71) | 66.98 (20.54) | 19.34 (14.80) | 3.21 (4.01) |
| *Does not meet guideline* | 115.83 (58.20) | 32.85 (22.53) | 6.58 (6.88) | 70.10 (21.48) | 19.30 (15.34) | 2.79 (3.63) |

*This table summarizes the mean daily duration (in minutes) of LPA, MPA, and VPA across demographic and behavioural subgroups in the UKBB and NHANES. Values are presented as means with standard deviations. LPA, MPA, and VPA were truncated at the 2.5th and 97.5th percentiles. Comprehensive weighting methods were applied to both cohorts.*

**Supplementary Figure 1:**
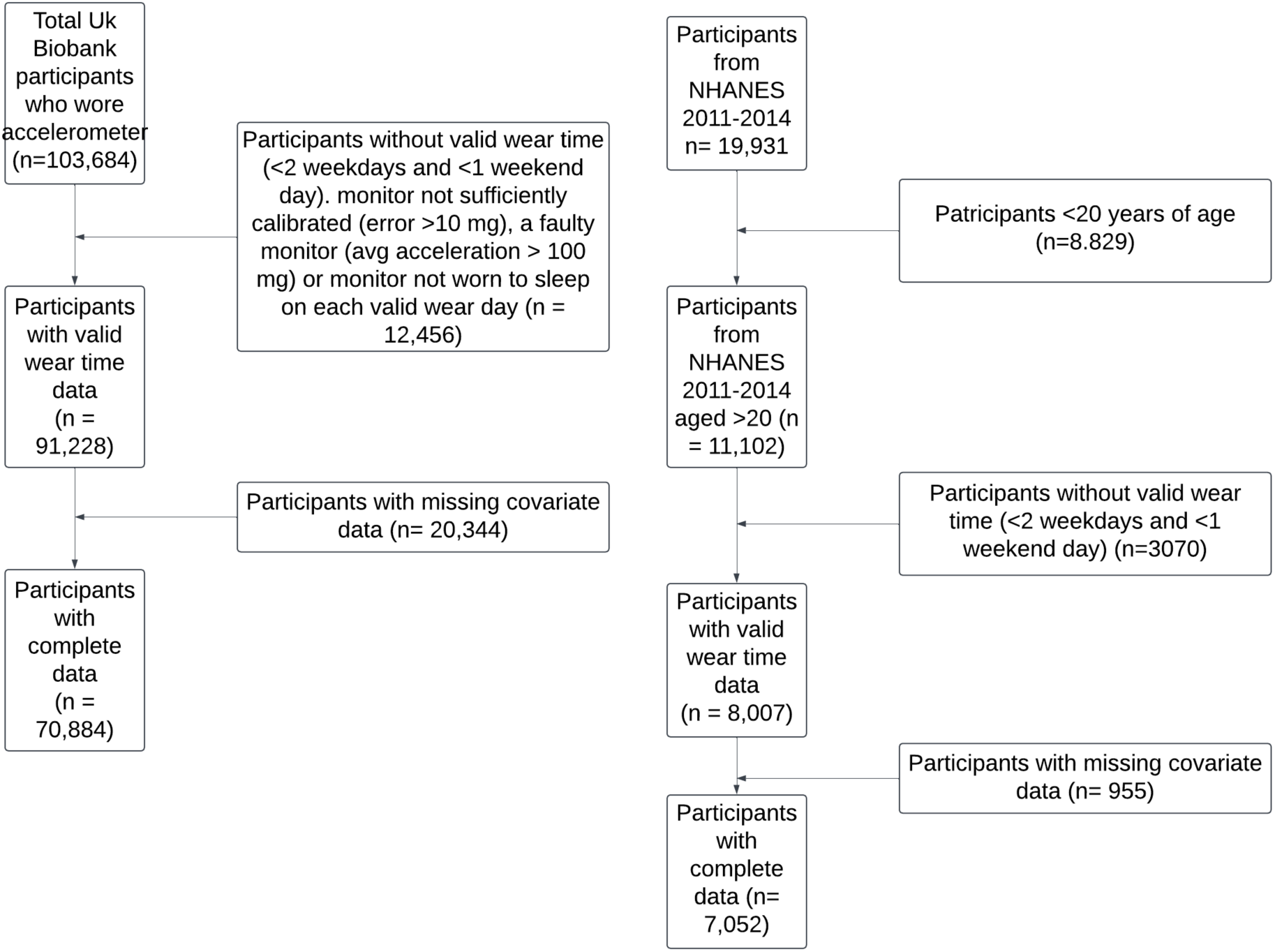
Flow diagram of UK Biobank and NHANES participants. Flow diagram illustrating participant inclusion and exclusion criteria for UKBB and NHANES. Participants were excluded if they were younger than 20 years, had fewer than three valid accelerometer monitoring days (including <2 weekdays and <1 weekend day), used an incorrectly calibrated or faulty monitor (error >10 mg), recorded low acceleration (<100 mg), or failed to wear the device during sleep on valid days. Missing covariate data were handled by exclusion in UKBB and imputation in NHANES. This figure presents the unweighted and untruncated sample prior to any analytic adjustments.

**Supplementary Figure 2.**
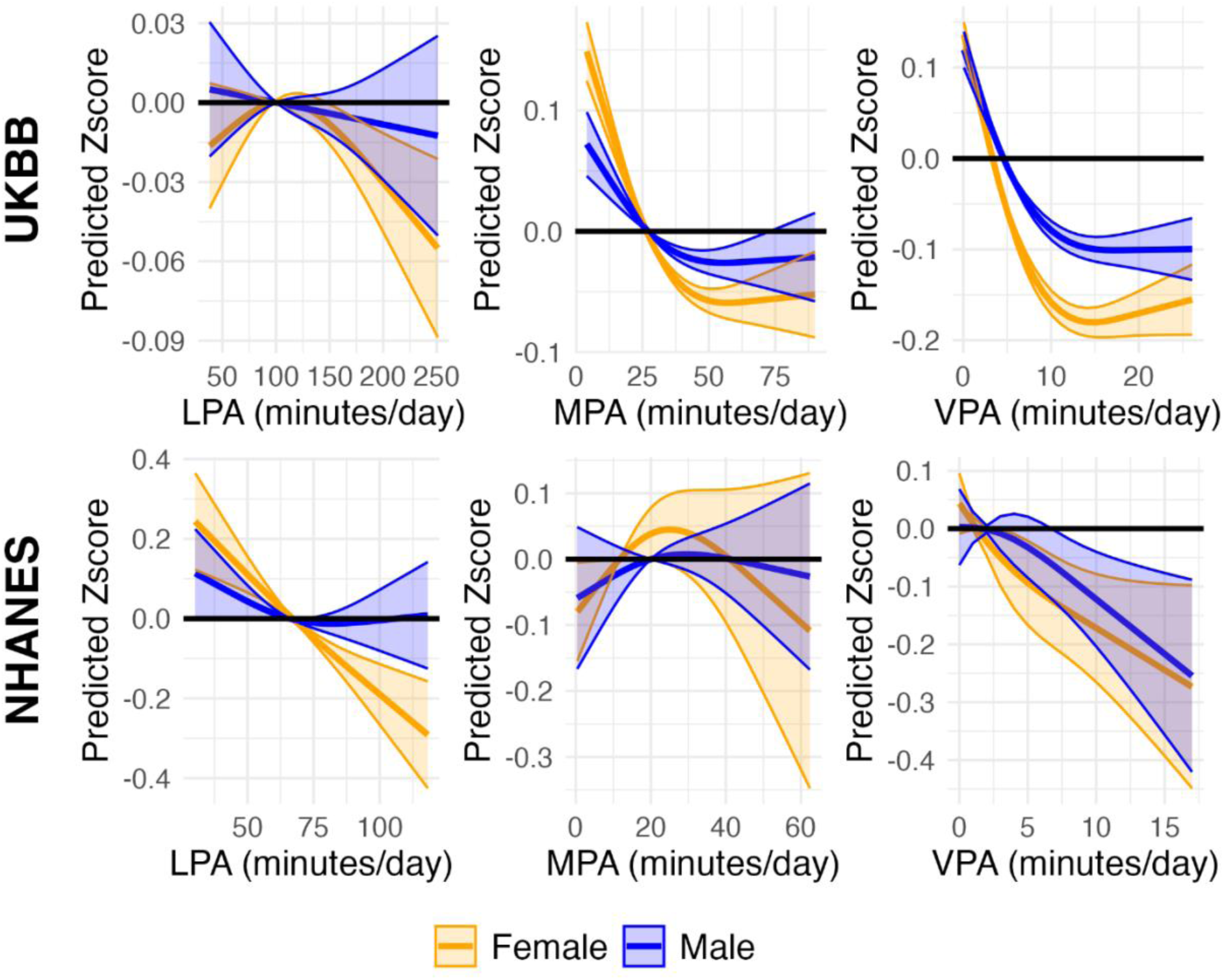
Sex-stratified dose-response relationships between daily duration of light, moderate, and vigorous physical activity and composite cardiometabolic risk z-score in UK Biobank and NHANES. Predicted composite cardiometabolic z-scores for cardiometabolic risk are plotted against LPA, MPA, and VPA, separately for males and females, in both the UKBB (top panels) and NHANES (bottom panels). Curves were estimated using restricted cubic spline regression adjusted for age, education level, smoking status, alcohol consumption, fruit and vegetable intake, previous cardiovascular disease, family history of cardiovascular disease, sleep duration, medication use, and ethnicity. Shaded areas represent 95% confidence intervals.

**Supplementary Figure 3.**
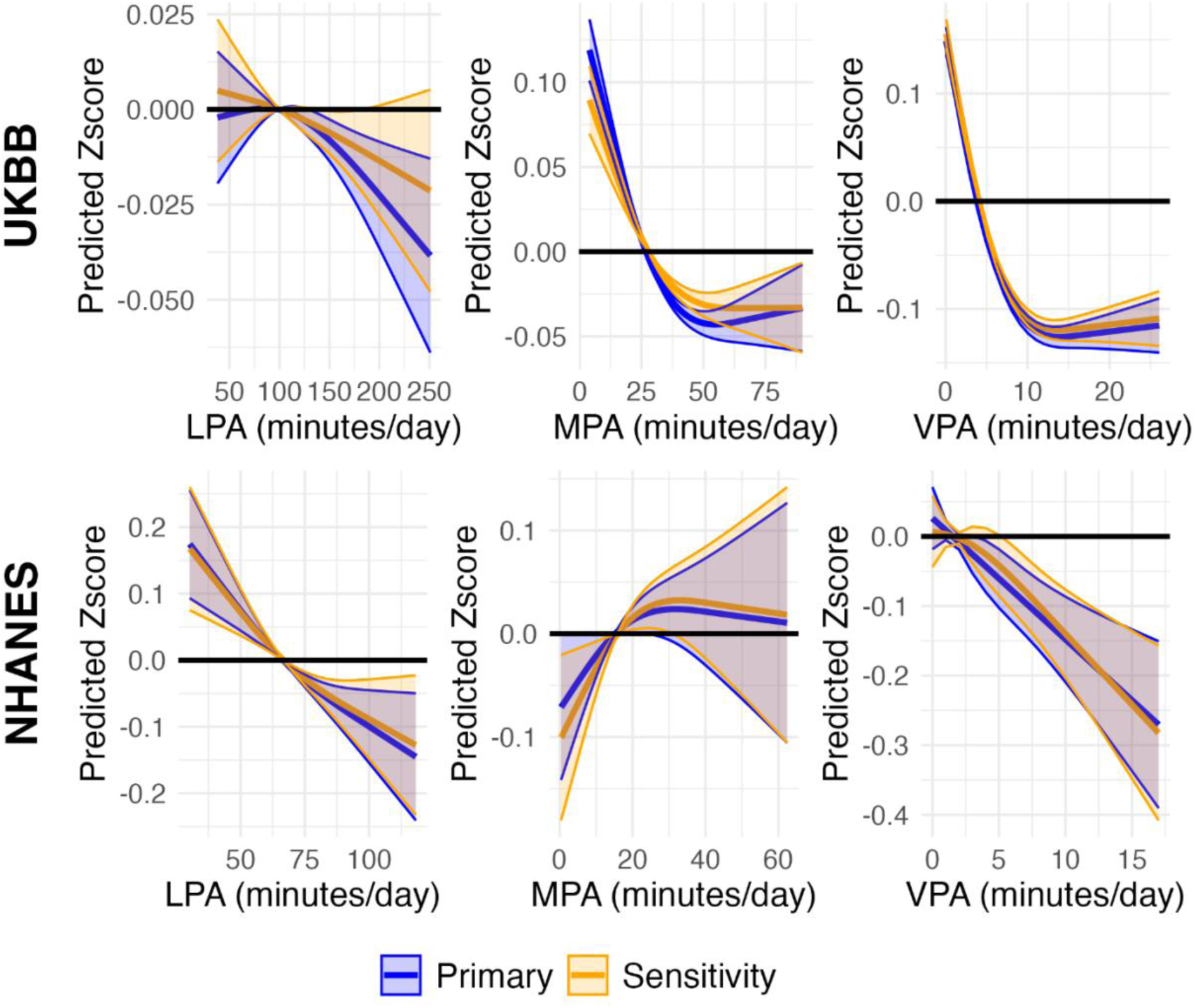
Dose-response relationships between daily duration of light, moderate, and vigorous physical activity and composite cardiometabolic risk z-score in primary and sensitivity analysis excluding participants with poor or fair self-rated health. The sensitivity analysis excluded participants who reported poor or fair self-rated health. Models were adjusted for age, sex, education level, smoking status, alcohol consumption, fruit and vegetable intake, previous cardiovascular disease, family history of cardiovascular disease, sleep duration, medication use, and ethnicity. Solid lines represent predicted z-scores, and shaded regions represent 95% confidence intervals.

**Supplementary Figure 4.**
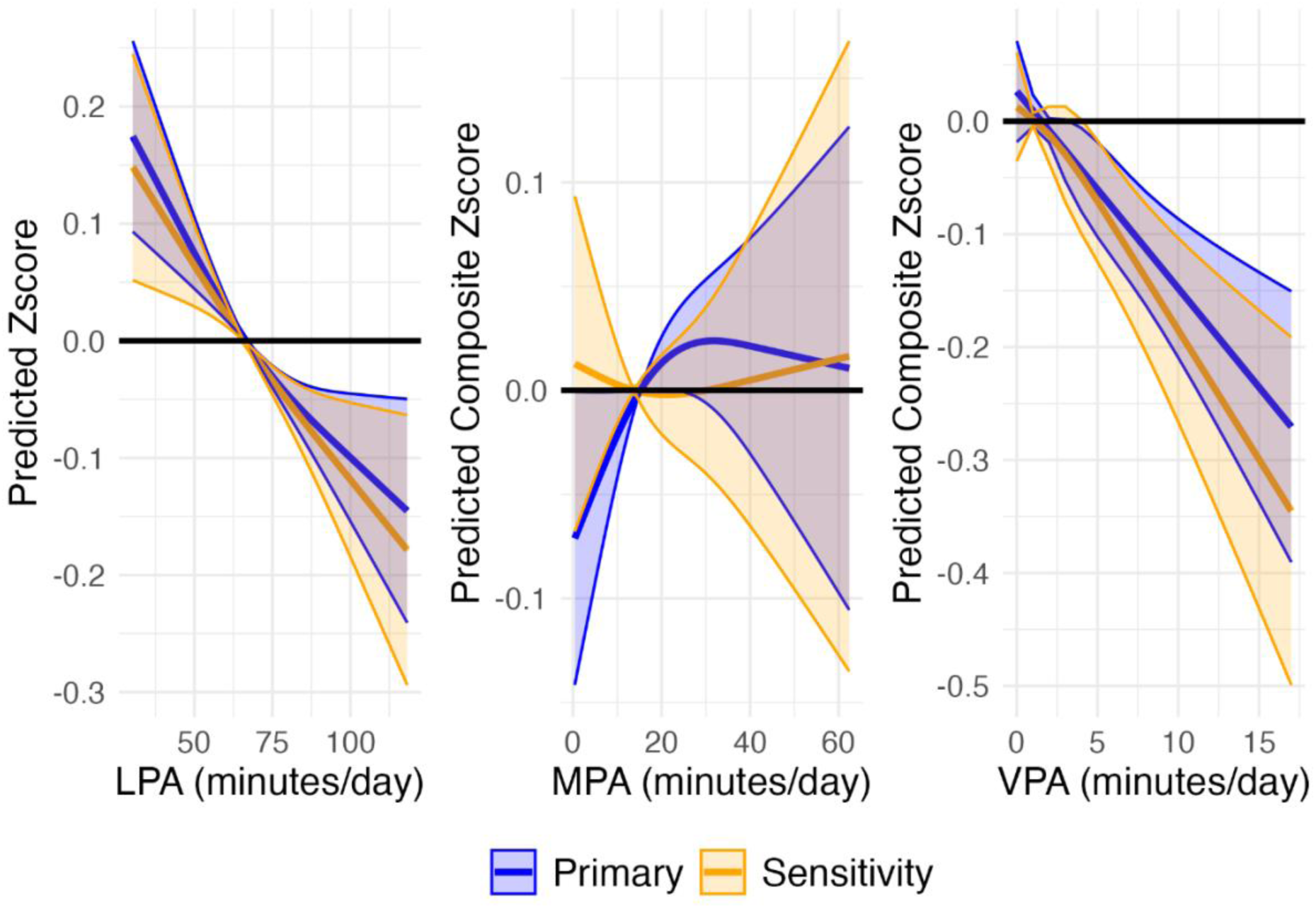
Dose-response relationships between daily duration of light, moderate, and vigorous physical activity and composite cardiometabolic z-score in primary analysis versus sensitivity analysis restricted to adults aged 40-79 years in NHANES. The primary analysis includes all eligible participants aged ≥20 years, whereas the sensitivity analysis excludes individuals outside the age range of 40-79 years to improve comparability with the UKBB age distribution. Predicted z-scores were estimated using restricted cubic splines with knots at the 10th, 50th, and 90th percentiles of each physical activity measure. Models were adjusted for age, sex, education level, smoking status, alcohol consumption, fruit and vegetable intake, previous cardiovascular disease, family history of cardiovascular disease, sleep duration, medication use, and ethnicity. Shaded areas represent 95% confidence intervals.

**Supplementary Figure 5.**
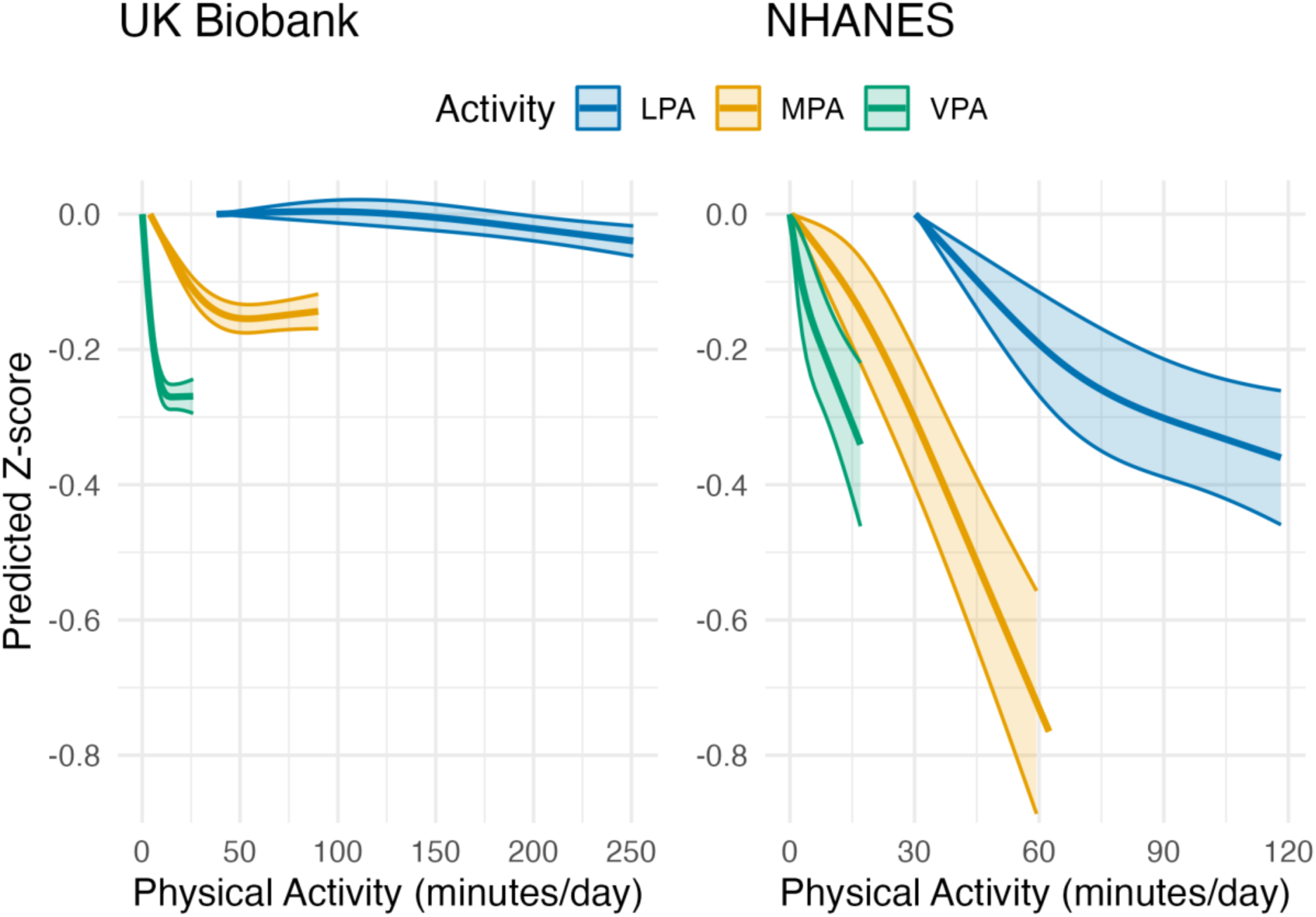
Unweighted dose-response relationships between daily duration of light, moderate, and vigorous physical activity and composite cardiometabolic z-score in UK Biobank and NHANES. The unweighted sensitivity analysis includes all eligible participants aged ≥20 years in both cohorts and was conducted to assess whether the observed dose-response patterns were influenced by weighting approaches. Predicted z-scores were estimated using restricted cubic splines with knots at the 10th, 50th, and 90th percentiles of each physical activity measure. Models were adjusted for age, sex, education level, smoking status, alcohol consumption, fruit and vegetable intake, previous cardiovascular disease, family history of cardiovascular disease, sleep duration, medication use, and ethnicity. Shaded areas represent 95% confidence intervals.

## Supplementary Methods

### Wearable physical activity intensity classification

PA was classified using a validated two-stage Random Forest algorithm. Each 10s window was assigned to one of four categories: sedentary (lying or sitting still), standing utilitarian (active sitting, standing still, active standing), walking, or running/high-energy activities (Diagram S1) ^1–3^. These activity types were subsequently collapsed into four intensity levels: sedentary, light, moderate, and vigorous. All windows classified as running/high-energy activities were automatically categorized as vigorous-intensity PA (≥6 METs)^4, 5^.

**Physical Activity Classification Scheme (Diagram S1).**

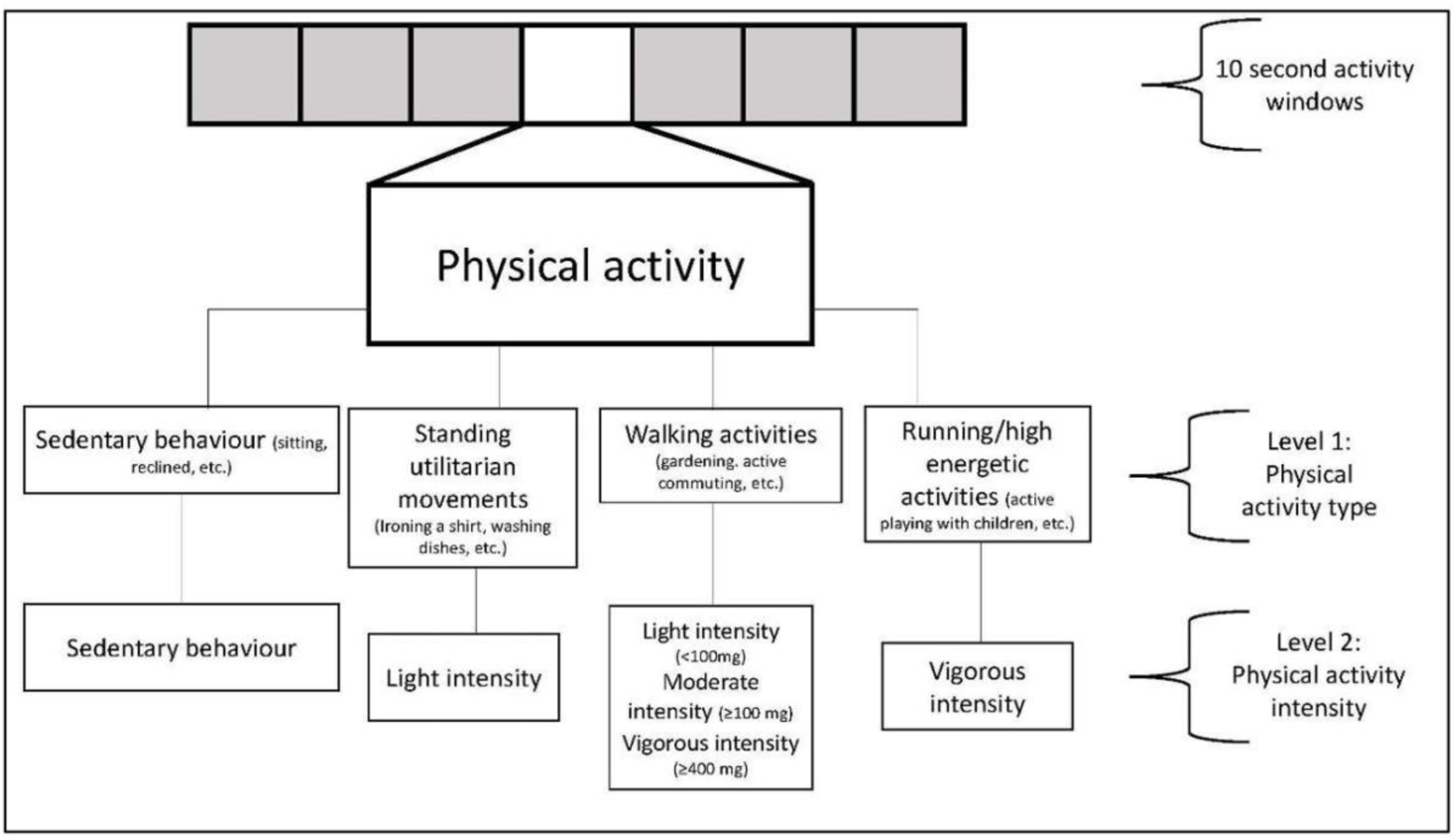

### Validation of the classification algorithm

The two-stage Random Forest classifier has been validated against direct observation in independent free-living samples from the US ^6^ and Australia ^7^. In these studies, 102 adults were video-recorded during structured and free-living activities, resulting in 105,767 labelled activity windows (17,627 minutes). Videos were continuously coded in Noldus Observer XT software, and activity labels were time-matched to accelerometer data.

Classifier performance was high across intensity levels, with sensitivities of 86.5% for sedentary, 71.2% for light, 85.4% for moderate, and 95.4% for vigorous intensity. Specificities exceeded 89% for all intensities. Overall accuracy was 84.6%, with a weighted kappa of 0.78 and an overall F-score of 83.8, supporting the robustness and generalizability of the algorithm across populations and contexts ^8^.

## Notes

### Competing Interest Statement

The authors have declared no competing interest.

### Author Declarations

The study used ONLY openly avaialbe human data that were originally located at NHANES and UK Biobank.

